# Network-level brain changes after ECT correlated with clinical outcomes in schizophrenia

**DOI:** 10.64898/2026.12.21.26371083

**Authors:** Andrew R. Pines, Garance Meyer, Frederic L.W.V.J. Schaper, Christopher Abbott, Amit Anand, Samantha Baldi, Hauke Bartsch, Leanna Bomer, Joan Camprodon-Gimenez, Leo Chen, Nicole Chiulli, Huiru Cui, Linda Van Diermen, Thanh Pierre Doan, Annemieke Dols, Philip van Eijndhoven, Louise Emsell, Alex Fornito, Arun Garimella, Alexis Giff, Calvin Howard, René Hurlemann, Dhruva Ithal, Anders Jorgensen, Maximilian Kiebs, Sara Larivière, Erica Nakano, Katherine Narr, Pia Nordanskog, Leif Oltedal, Olga Therese Ousdal, Nanditha Rajamani, Ronny Redlich, Neelabja Roy, Alexander Sartorius, David Silbersweig, Carles Soriano-Mas, Akihiro Takamiya, Yingying Tang, Xiaochen Tang, Joseph J. Taylor, Jagadisha Thirthalli, Avin Veerakumar, Jeroen van Waarde, Aaron Warren, Antoine Yrondi, Patricia Zvarova, Michael D. Fox, Jijun Wang, Guido van Wingen, Urvakhsh Meherwan Mehta, Miklós Árgyelán, Shan Siddiqi

**Author notes:** Contributed equally (Miklós Árgyelán, Shan Siddiqi).

## Abstract

**Introduction:** Electroconvulsive therapy (ECT) induces changes in grey matter volume, but studies in schizophrenia differ on whether, and in which regions, these changes relate to clinical outcomes. Here, we tested if grey matter changes after ECT converge on a common functional network associated with improvement in psychotic symptoms.

**Methods:** We mapped change in grey matter volume after ECT for 57 participants with schizophrenia from two sites. Using these maps as seeds in a normative connectome (n=1,000), with each voxel weighted by its volume change, we computed functional connectivity (FC) of change in grey matter volume maps for each participant. Correlating these FC maps with change in psychotic symptoms after ECT yielded a group-level ECT psychosis FC map. We compared this group-level map with a published FC map of lesions that cause psychosis. As a measure of symptom specificity, we tested if this lesion psychosis FC map also correlated with clinical improvement in a large cohort treated with ECT for depression (n=528).

**Results:** In a cross-site validation, the ECT psychosis FC map of one site was associated with psychotic symptom improvement in the other (r=0.26, one-tailed p=0.029). The group-level ECT-derived FC map and lesion-derived FC map were highly similar (r=0.81; p=0.012), which ranked first among 45 FC maps derived from lesions that caused other symptoms. In the depression cohort, the lesion-derived psychosis FC map did not correlate with depression outcomes (r=0.044, p=0.32; rank 29^th^ of 45 network FC maps).

**Conclusions:** The functional connections of ECT-induced volume changes correlate with clinical outcomes in schizophrenia. The functional maps derived from ECT-induced volume changes and lesions are highly similar, suggesting both may map an underlying network that influences psychotic symptoms. These maps may help guide neurostimulation targeting in schizophrenia.

## Introduction

Electroconvulsive therapy (ECT) is effective at reducing symptoms of treatment-resistant schizophrenia^1^ and causes brain-wide changes in grey matter volume (ΔGMV), prominently in the mesial temporal lobe and variable across other regions^2^. Studies investigating if changes in specific brain regions correlate with treatment outcomes in schizophrenia have reported inconsistent results^3–10^ (Supplementary Table 1).

One explanation for these inconsistent results is that separate brain regions may modulate symptoms through a shared network^11^. This explanation is supported by lesion studies that show lesions, causing the same symptom but affecting different brain regions, share connections to a common functional network^12,13^. Further, in atrophy studies, atrophy in individuals with the same disorder can occur throughout the brain^14–16^ but frequently falls within common functional networks^14,17,18^. These findings may be relevant for neurostimulation, as functional networks derived from focal brain changes align with effective neurostimulation targets across neuropsychiatric disorders^19–23^, most clearly for depression^24,25^. Studies of brain changes following ECT for depression have shown that multiple brain regions are associated with treatment response^26^, and brain changes within a functional depression network were associated with depression outcomes following ECT^27^. Therefore, although ΔGMV in any one brain region has not consistently correlated with clinical improvement following ECT in schizophrenia, ΔGMV across brain regions may converge on a common functional network related to clinical outcomes.

A candidate network comes from our prior work mapping the functional connectivity (FC) of lesions causing psychosis^28^. Lesions that caused psychosis shared a common, statistically robust pattern of FC to a network of brain regions, here referred to as the ‘lesion psychosis FC map’. If brain damage to this network can cause psychosis, ECT-induced brain changes connected to the same network may relieve psychosis.

Here, we mapped the FC of ECT-induced brain changes in 57 participants with schizophrenia across two sites and correlated these FC maps with each participant’s change in psychotic symptoms after ECT. We compared the resulting group-level map — termed the ‘ECT psychosis FC map’ — to the previously published lesion psychosis FC map^28^ (Figure 1). We evaluated cross-site generalizability, tested the specificity of the correlation between ECT outcomes and the lesion psychosis FC map to positive and negative symptoms, and ranked the correlations between the ECT psychosis FC map and FC maps derived from brain perturbations that caused 45 different disorders. To determine whether the lesion psychosis FC map is specific to psychosis rather than a general marker of response to ECT, we repeated these analyses in 528 participants who received ECT for depression. Finally, we asked whether the lesion psychosis FC map is relevant to other forms of neurostimulation. We performed a reanalysis of an independent, randomized sham-controlled transcranial magnetic stimulation (TMS) trial that reported a lower risk of conversion to psychosis in a population at clinical high risk for psychosis at one-year follow-up (n=55)^29^. We tested whether connectivity between the stimulation site and the lesion psychosis FC map was relevant to psychosis outcomes in this trial.

**Figure 1.**
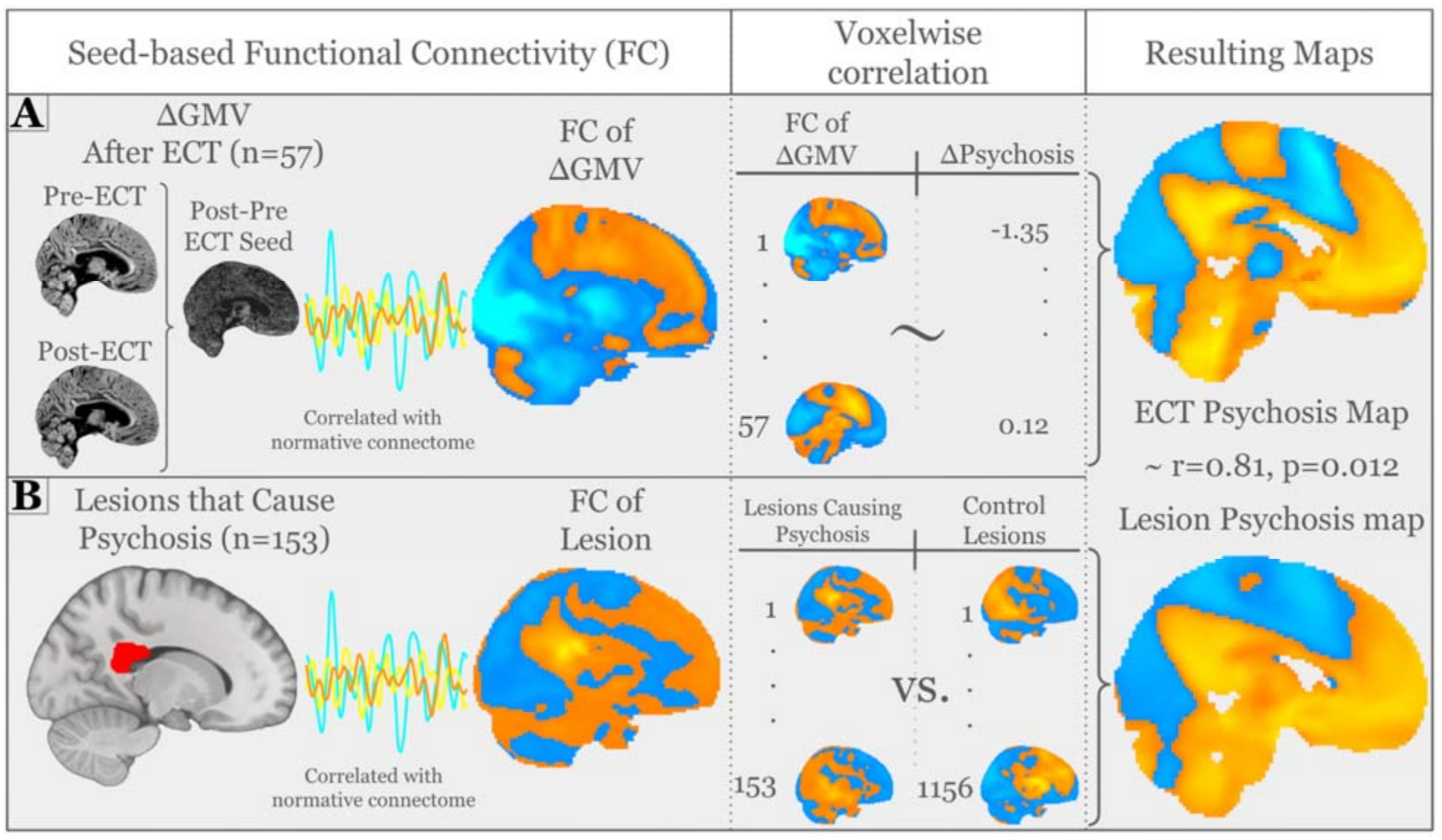
Network mapping of volume changes after ECT and lesions causing psychosis. a) Seed-Based Functional Connectivity (FC): Grey matter volume change (ΔGMV; post-treatment minus pre-treatment) was measured for each of 57 participants with schizophrenia who received electroconvulsive therapy (ECT). Each participant’s ΔGMV map was used as a weighted seed in a resting-state connectome of 1,000 healthy adults^37^ to estimate FC. Voxelwise Correlation: These FC maps were then correlated with total psychotic symptom change across participants with study site as a covariate. Resulting Maps: This voxelwise analysis generated a group-level ‘ECT psychosis FC map’ of the strength of correlation between the FC at each voxel and the change in psychotic symptoms. b) Seed-Based Functional Connectivity (FC): This panel represents an analysis done in a previous study^28^. 153 lesions causing psychosis were collected and used as seeds in the same resting-state connectome. Voxelwise Correlation: The 153 FC lesion maps were compared to 1,156 control lesions that did not cause psychosis in a voxelwise two-sample t-test. Resulting Maps: The resulting ECT and lesion psychosis FC maps were spatially similar (r=0.81, 10k permutations p=0.012).

## Results

### Participants

#### Schizophrenia

57 participants with schizophrenia underwent T1-weighted structural MRI before and after a course of ECT at two sites. The Northwell cohort (n = 28) received bitemporal ECT and was assessed weekly with the Brief Psychiatric Rating Scale (BPRS). The National Institute of Mental Health and Neurosciences (NIMHANS) cohort (n = 29) received bifrontal ECT and was assessed with the Scale for the Assessment of Positive Symptoms (SAPS) and the Scale for the Assessment of Negative Symptoms (SANS) before ECT and within 48—72 hours after the last ECT session. All analyses used within-site z-scored psychotic symptom change and all group-level and cross-site analyses adjusted for site. Participants were of comparable age (37.5 ± 11.1 vs 34.7 ± 10.5 years) and sex distribution (32.1% vs 44.8% female) (Supplementary Table 2).

#### Depression

To test whether the FC pattern observed in schizophrenia was specific to psychotic symptoms, we used the Global ECT-MRI Research Collaboration (GEMRIC) dataset^30,31^ as a non-schizophrenia control cohort. GEMRIC is a multisite consortium of imaging before and after ECT in subjects with depression. This cohort controls for general effects of ECT that influence depression, as these participants received ECT for a different illness than the schizophrenia cohort. We analyzed all available subjects who had both imaging and depression ratings before and after ECT (n=528 across 27 sites). Depression was scored using the Hamilton Depression Rating Scale (HAM-D) in 293 subjects (mean 23.6 ± 6.6), the Montgomery–Åsberg Depression Rating Scale (MADRS) in 121 subjects (mean 33.8 ± 8.6), and both scales were employed in 114 subjects (Supplementary Table 2). Depression rating was z-scored within scales to enable cross-scale analyses. In subjects who had both HAM-D and MADRS scores, we used the mean of the two z-scores.

#### Clinical High Risk for Psychosis

55 participants at clinical high risk for psychosis were analyzed from a randomized, sham-controlled trial of personalized TMS at Shanghai Mental Health Center^29^. Participants were randomized to active (n=30 with one-year follow-up) or sham (n=25) TMS delivered to an individualized left parietal target of peak hippocampal connectivity. Participants were followed for one year for conversion to psychosis, defined as a rating of 6 on at least one positive symptom item on the Structured Interview for Prodromal Syndromes (SIPS)^29^. The arms were of comparable age (18.7 ± 5.8 vs 19.6 ± 6.2 years) and baseline symptom severity (SIPS total 34.2 ± 11.7 vs 32.9 ± 13.8) but differed in sex distribution (60.0% vs 28.0% female) (Supplementary Table 2).

### Grey Matter Parcellation

To investigate if any individual brain region correlates with change in psychotic symptoms, we first quantified the change in grey matter volume (ΔGMV) at each voxel with the Computational Anatomy Toolbox (CAT12) longitudinal pipeline. We calculated the difference between pre-ECT and post-ECT time points using the SPM ImCalc tool recommended by CAT12^32^, yielding maps of voxelwise ΔGMV following ECT (Figure 1a, ‘Seed-based functional connectivity’).

To test individual brain regions with different parcellation methods, we additionally derived several parcellation options from the CAT12 and the FreeSurfer longitudinal modules (Schaefer^33^ + Tian^34^, Desikan–Killiany–Tourville^35^, and NextBrain^36^ parcellations), and vertex-wise grey matter volume changes from the FreeSurfer longitudinal pipeline. ECT increased total grey matter volume (mean +12.3 ml, measured by CAT12; Supplementary Table 3; Supplement 1, “Grey matter volume changes from ECT”) and was widespread (mean increase in 77 of 80 FreeSurfer regions, Supplementary Figure 1), consistent with prior work^2^. We then tested whether ΔGMV in any single region, voxel, or vertex correlated with change in total psychotic symptoms after ECT (Spearman correlation, controlling for site). No region, voxel, or vertex survived Benjamini-Hochberg false discovery rate correction (Supplementary Table 4).

### Functional Mapping and Correlation with Psychotic Symptoms

Next, we tested if a network of ΔGMV correlates with change in psychosis. We used each participant’s unthresholded ΔGMV maps as seeds, weighted by volume change in each voxel, in a normative functional connectome (n=1000)^37^, yielding voxelwise FC maps of ΔGMV following ECT (Figure 1a, ‘Voxelwise correlations’). We then correlated the FC value in each voxel with the change in psychosis symptom severity across participants. The resulting group-level map encoded the degree to which the FC of ΔGMV at each voxel correlated with psychotic symptom change after ECT. We refer to this map as the ‘ECT psychosis FC map’ (Figure 1a, ‘Resulting maps’).

To test whether this network-level relationship generalizes across sites, we performed a cross-site validation. First, we generated a ‘training map’ from the Northwell site using the same steps as above: we correlated the FC of voxelwise ΔGMV with post-ECT change in psychosis symptom severity across participants in that site, yielding a group-level FC map for the Northwell site. Next, we calculated a single score for each participant at the NIMHANS site by multiplying each voxel in each individual’s FC of ΔGMV map with the same voxel in the group-level Northwell training FC map. We hypothesized this score would correlate with change in psychotic symptom response to ECT in the held-out site. We then performed the same analysis using NIMHANS as the training site to score participants at the Northwell site. Having obtained a score for each participant, we then computed the partial Spearman correlation between each participant’s score and their psychosis outcome, controlling for site. These scores correlated with change in total psychotic symptoms in the held-out site (r=0.26, p=0.029). The cross validation was repeated with each training map generated from positive symptoms (r=0.24, p=0.036), and negative symptoms (r=-0.04, p=0.62) (Supplementary Figure 2).

### Correlation Between ECT Psychosis FC Map and Lesion Psychosis FC Map

The ECT psychosis FC map was spatially similar (Spearman r=0.81, p=0.012) to the lesion psychosis FC map (Figure 1, ‘Resulting Maps’). We calculated statistical significance using a symptom-label permutations test, in which we randomly shuffled each participants clinical outcome against a different participants neuroimaging 10,000 times. For each permutation, we recomputed the voxelwise correlation between FC and each permutation of psychosis scores, generating 10,000 FC maps with no correlation between voxelwise FC and change in psychosis. This correlation remained significant when adding total GMV change and baseline symptom severity as covariates (r=0.78, p=0.021). As an additional analysis to account for spatial autocorrelation, we used a method known as eigenstrapping^38^ which generates a null distribution with 100,000 surrogate maps that preserve the spatial autocorrelation of the ECT psychosis FC map. The correlation of r=0.81 between the ECT and lesion psychosis FC maps remained significant using the eigenstrapping method (p<0.00001) (Supplement 1, “Eigenstrapping”).

ECT primarily causes gain of GMV across brain regions, but some individuals in our cohort had volume decrease in some voxels. To determine if the ECT psychosis FC map was driven by volume gain or volume loss, we performed the same analyses above using only voxels where individuals exhibited volume gain and, separately, only voxels with volume loss. Neither analysis reproduced an ECT map significantly similar to the lesion psychosis FC map (GMV gain only: r = 0.56, p = 0.21, 10k permutations; GMV loss only: r = 0.70, p = 0.14), suggesting the correlation with the lesion psychosis FC map may depend on the overall pattern of ΔGMV.

To test whether brain changes within the lesion psychosis FC map correlate with outcomes in individual ECT participants, we correlated each participant’s FC of ΔGMV with the lesion psychosis FC map. Across both cohorts, individual alignment with the lesion psychosis FC map was associated with change in total psychotic symptoms (r=0.31, p=0.021; Figure 2a). To test an alternative measure, we computed the spatial correlation between each participant’s raw ΔGMV map and the lesion psychosis FC map. The raw ΔGMV within the lesion psychosis FC map correlated significantly with outcomes (r=0.30, p=0.025, Figure 2b). In both analyses, psychotic symptoms improved more in participants whose volume gain was functionally connected to negative regions of the lesion psychosis FC map.

**Figure 2.**
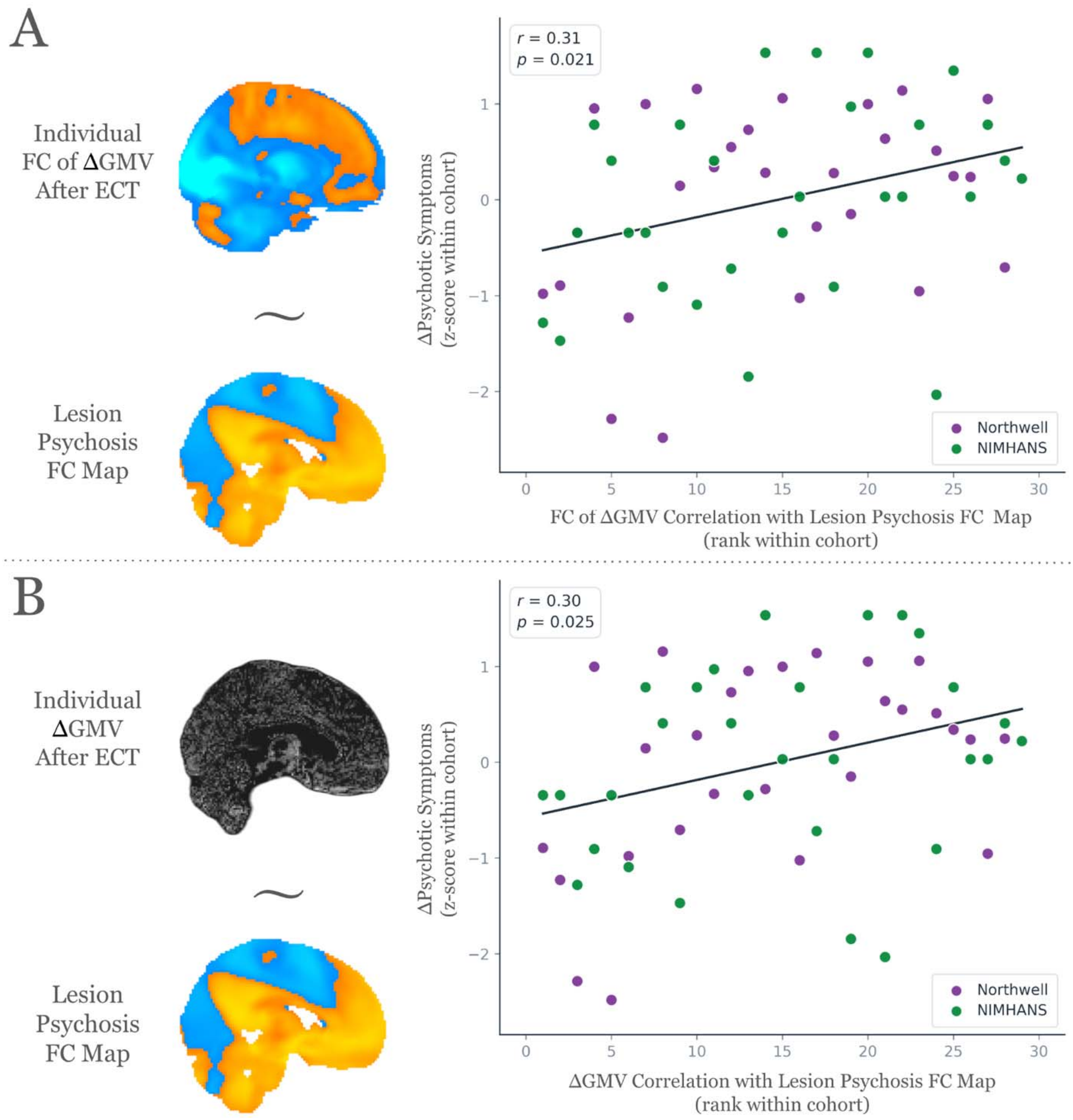
Similarity Between Individuals’ Brain Changes and Lesion Psychosis FC Map Correlated with Psychosis Outcomes. a) Spearman correlation between each participant’s functional connectivity (FC) map of grey matter volume change (ΔGMV) after electroconvulsive therapy (ECT) and the lesion psychosis FC map was associated with total psychotic symptom change (r=0.31, p=0.021). b) Spatial similarity of the raw ΔGMV map and the lesion psychosis FC map was associated with symptom change (r = 0.30, p = 0.025). For both panels, lower values on the y-axis indicate greater reduction in psychotic symptoms. Spearman correlations were computed separately in each cohort, Fisher z-transformed, weighted by n-3, and converted back to r. Each point represents one participant (n=57): purple, Northwell (n=28); green, National Institute of Mental Health and Neurosciences (NIMHANS; n=29), with both axes displaying within-cohort ranks and black lines showing descriptive linear fits.

To determine if this correlation was specific to positive or negative symptoms of schizophrenia, we repeated the above analysis to see if the similarity between each participant’s FC of ΔGMV after ECT and the lesion psychosis FC map was correlated with change in only positive or only negative symptoms. The correlation between each individual’s FC of ΔGMV map and the lesion psychosis FC map was correlated with change in positive symptoms (r=0.29, p=0.032), the correlation with negative symptoms was in the same direction but not significant (r=0.21, p=0.137).

### Specificity Among Networks Maps

To determine specificity among available network map comparators, we computed the spatial correlation between the ECT psychosis FC map and 45 FC maps that were derived from brain perturbations that caused specific symptoms. The ECT psychosis FC map was most highly correlated with the lesion psychosis FC map at r=0.81 (Figure 3). The median of the absolute values of all 45 maps’ correlations was r=0.31.

**Figure 3.**
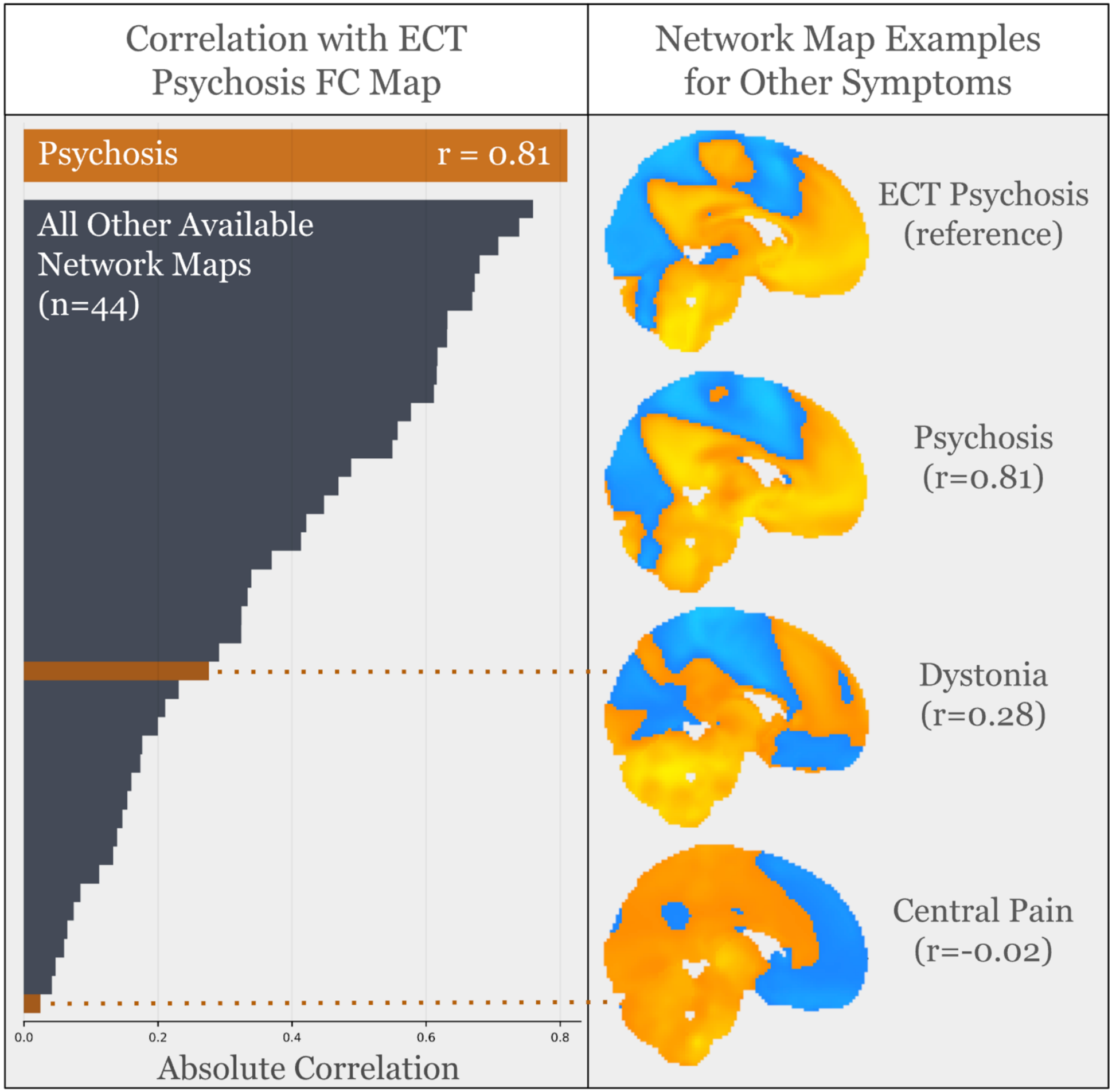
Spatial Similarity of ECT Psychosis FC Map to Lesion FC Maps. Left panel: Rank of 45 network maps by the absolute value of their spatial correlation with the ECT psychosis FC map. The lesion psychosis FC map showed the largest absolute correlation (r=0.81, shown at top in separate color from other 44 network maps). Right panel: Whole-brain maps of the ECT psychosis FC map and the lesion psychosis FC map, along with two example network maps derived from lesions causing dystonia and central pain syndrome.

We then tested if two generic features of brain organization – the principal gradient of cortical organization^39^ and the weighted degree of the normative connectome – could account for the association between the lesion psychosis FC map and individual ECT outcomes. (Supplement 1, Principal Gradient and Connectome Degree Controls). The association between alignment with the lesion psychosis FC map and outcomes remained significant when adding each participant’s alignment with the principal gradient (r=0.35, p=0.012; cortical voxels only) or with the weighted degree of the normative connectome (r=0.30, p=0.029) as a covariate.

### Specificity of the Lesion Psychosis FC Map to Psychotic Symptoms

To determine if the lesion psychosis FC map could be a marker of general symptom improvement after ECT, we repeated the above analyses in the GEMRIC depression cohort. First, we tested whether the FC of ECT-induced brain changes can be a marker of depression outcomes in this cohort. As with our analysis of the psychosis data, we correlated the FC maps of ΔGMV after ECT with each participant’s depression outcome, generating a group-level ‘ECT depression FC map’. We performed a leave-one-site-out (LOSO) validation of this map across the 27 GEMRIC sites (weighted mean r=0.11, range −0.47 to 0.79, positive at 21 of 27 sites; one-tailed p=0.027, 10k permutations), suggesting that FC of ΔGMV after ECT may be sensitive to depression outcomes in this cohort. FC of ΔGMV was associated with depression outcomes at held-out sites in participants who received bitemporal ECT (LOSO: weighted mean r=0.27, range 0.025 to 0.55, one-tailed p=0.009, positive in 9/9 sites), but not for electrode placements of right unilateral (weighted mean r=0.09, one-tailed p=0.17, positive in 10/18 sites) or combined bitemporal and right unilateral (weighted mean r=-0.16, range -0.45 to 0.60, one-tailed p=0.76, positive in 3 of 6 sites) (Supplementary Figure 2).

We then correlated this ECT depression FC map with each of the 45 lesion network maps. Across participants, alignment with the lesion psychosis FC map did not correlate with depression outcomes (r=0.044, p=0.32), ranking 29th of 45 lesion maps in r value (Supplement 1, “Correlation of network maps and FC of ΔGMV in GEMRIC”).

### Reanalysis of TMS Trial in Clinical High Risk for Psychosis

We next tested if the lesion psychosis FC map is relevant to targeting in an independent TMS trial. To perform this analysis, we required a TMS trial with both psychosis outcomes and stimulation site coordinates that varied by person. We analyzed data from a randomized, sham-controlled trial of personalized TMS in 55 participants at clinical high risk for psychosis. Participants were targeted at the individualized point of peak hippocampal connectivity to the parietal lobe, resulting in anatomical variability in each participant’s stimulation site^29^. The trial was conducted prior to the publication of the lesion psychosis FC map, so the investigators were unaware of where the stimulation sites were relative to the lesion psychosis FC map. In the original trial, participants who received active TMS converted to psychosis less often than those who received sham TMS over one year of follow-up (6.7% active arm vs 28.0% sham arm; p=0.03, chi-squared test)^29^. For each participant, we found the Pearson correlation of the TMS-induced electrical field and the lesion psychosis FC map, yielding a single measure of how strongly each stimulation site was connected to the lesion psychosis FC map. In a two-sample t-test of the active arm alone, participants whose stimulation site was more connected to the lesion psychosis FC map were less likely to develop psychosis during the follow-up period (p=0.019, Figure 4).

**Figure 4.**
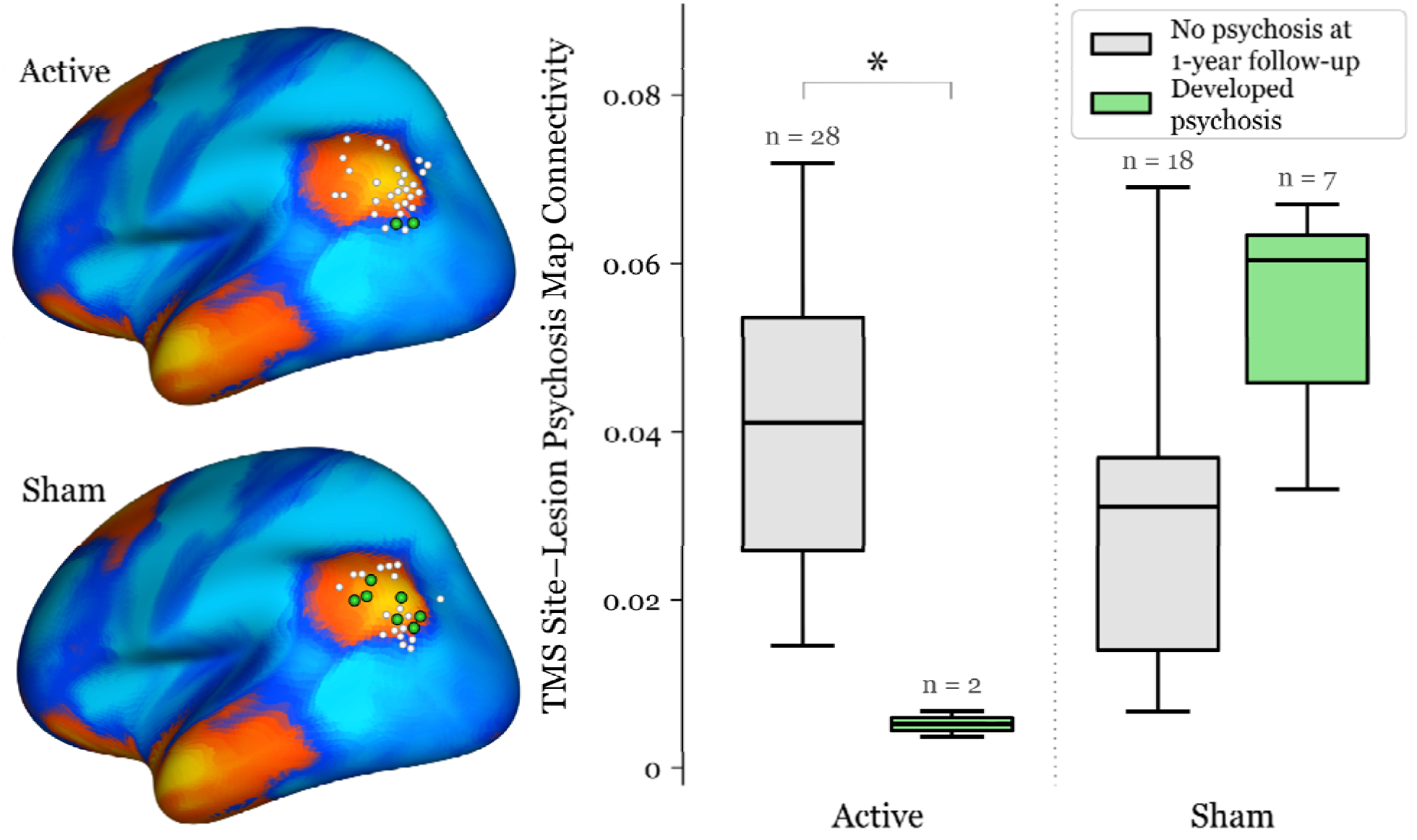
Stimulation-site connectivity and conversion to psychosis in an independent randomized controlled trial. Fifty-five participants at clinical high risk for psychosis received active (n=30) or sham (n=25) TMS at individualized left parietal targets and were followed for one year. Left panel: stimulation sites are displayed on the lesion psychosis FC map, with white markers indicating participants without psychosis at follow-up and green markers indicating participants who developed psychosis. Right panel: connectivity between the modeled stimulation site and the lesion psychosis FC map is shown by treatment arm and outcome. Boxes span 25th–75th percentiles, horizontal lines mark medians, and whiskers extend to the most extreme values within 1.5 times that range; one outlier (active arm, no psychosis, connectivity −0.018) is not shown. The association between connectivity and conversion differed by treatment arm in a linear regression model adjusted for age, sex, and education (treatment × connectivity interaction, F(1, 48) = 13.8, p < 0.001).

## Discussion

ECT is an effective treatment for positive symptoms of schizophrenia that causes changes in grey matter volume, but it has been uncertain if the efficacy of ECT is related to brain changes in specific networks. To address this question, we studied multiple datasets of patients receiving ECT for schizophrenia. We found that functional connectivity of neuroanatomical changes with ECT for schizophrenia mapped similarly to lesions that have previously been shown to cause psychosis^28^. This effect was specific to the lesion-derived psychosis FC map relative to network maps of other symptoms and did not generalize to depression outcomes in an independent cohort. These findings have several key implications.

First, we found that ECT-induced changes in psychosis can be localized to a discrete FC pattern. Network-level maps were associated with clinical outcomes in held-out participants, both across the two schizophrenia cohorts and across 27 depression sites. This was only detectable when using network-level analyses, as no changes within individual brain regions were associated with change in psychotic symptoms in this sample. These findings add to evidence that the clinical relevance of ECT-induced ΔGMV may be better understood at the level of distributed brain networks rather than individual regions^26,27,40,41^. In an exploratory analysis of held-out participants treated with bilateral ECT, training-map scores tracked symptom change to a similar degree in both cohorts (schizophrenia, r=0.26; depression, r=0.27), but not in depression participants treated with right unilateral ECT (r=0.09), suggesting that FC of ECT-induced changes may relate more closely to clinical outcomes with bilateral electrode placement. In addition, these results raise important questions about whether ECT can be optimized to maximize the likelihood of producing this network-level change. Prior studies have shown that ECT-induced volume changes are most prominent in the regions underlying the electrode placement^42–44^, suggesting that network localization could guide electrode placement in increasingly precise ECT approaches^45^.

Second, ECT-induced changes and lesions relevant to psychosis converged on a similar pattern of functional connectivity. These corroborating results from distinct sources improve confidence in the relevance of these functional connections to psychotic symptoms^46,47^. The ECT psychosis FC map correlated more strongly with the lesion psychosis FC map than with any of the 44 other network maps derived from brain perturbations that caused non-psychotic symptoms. This association was significant for positive symptoms of schizophrenia, which may be expected as 1) the lesion psychosis FC map was derived from lesions that cause positive symptoms of psychosis^28^, 2) ECT is more effective for positive symptoms than negative symptoms of schizophrenia^48^, and 3) most of the participants with schizophrenia had a more prominent change in positive symptoms than negative symptoms, allowing for an effect to be more easily detected (Supplementary Table 2). Within GEMRIC, the lesion psychosis FC map did not correlate with changes in depression. Together, these findings suggest that analysis of functional connections of brain perturbations related to psychosis may converge on a common brain network.

Third, in an exploratory analysis of an independent, randomized, sham-controlled trial of TMS in participants at clinical high risk for psychosis, stimulation sites with higher connectivity to the lesion psychosis FC map were associated with lower conversion to psychosis. Although the sample was too small to test for convergence of a psychosis network across neurostimulation modalities, these results provide a hypothetical network-target for TMS.

### Limitations

Our study has several limitations. First, the brain changes we studied here were correlated with clinical outcomes and may not be involved in causal mechanisms of symptom improvement. Second, the sample is modest (n=57 ECT, n=30 TMS) and confidence in these results would be augmented by independent replication and a larger cohort of participants. Third, the two schizophrenia sites were from different populations, employed different symptom instruments and electrode placement sites, varied in ECT sessions, and heterogeneity of symptoms in schizophrenia is incompletely captured by clinical scales. Although this may introduce noise to the analysis, it is also a strength of the study that network-level volume change correlated with psychosis across two bilateral electrode placements and symptom heterogeneity. Fourth, there may be additional factors that influence ECT-induced changes, such as medications, genetics, chronicity, and other unmeasured variables. Fifth, analyzing volume increases and volume decreases alone did not show whether these results were driven primarily by volume increases in brain regions anticorrelated to the lesion psychosis FC map or volume decreases correlated to the lesion psychosis FC map. Volume increase in the hippocampus, a relative peak in the lesion psychosis FC map, has been linked to worsened cognitive outcomes^49^, suggesting volume increases by themselves may be associated with adverse effects on brain networks. Sixth, connectivity was estimated from a normative connectome rather than individual functional imaging, which can better account for inter-individual and diagnostic variability. Notably, individualized targeting may require personalized connectivity to this map, as has been shown in TMS^50^. Lastly, registering individual brains to MNI space may introduce artifacts or erase signal. Although the CAT12 pipeline, employed in the present study, has been shown to mitigate this concern, it remains a source of noise that may attenuate the observed effect size^32,51,52^.

### Conclusions

ECT-induced volume changes correlated with clinical outcomes in schizophrenia are anatomically heterogeneous but share common functional connections. These connections are significantly similar to the functional connections of lesions that cause psychosis, suggesting both approaches map an underlying network that influences psychotic symptoms. These results may help inform network-targeting in neurostimulation therapies for schizophrenia.

## Methods

### Study design and participants

We retrospectively analyzed two independent cohorts of participants with schizophrenia who underwent T1-weighted MRI before and after a clinical course of ECT. The Northwell cohort comprised 28 participants treated at Zucker Hillside Hospital (Northwell Health), New York, USA with bitemporal ECT. The National Institute of Mental Health and Neurosciences (NIMHANS) cohort comprised 29 participants with schizophrenia treated at NIMHANS, Bengaluru, India with bifrontal ECT. All NIMHANS participants were taking clozapine (mean dose 321.6 ± 150.0 mg/day) and received a mean of 7.6 ± 1.0 ECT sessions (range 6–10); all participants in the Northwell cohort were on a second-generation antipsychotic and received a mean of 16.5 ± 4.4 ECT sessions (range 4–21). Both source studies were approved by their local institutional review boards and participants provided written informed consent. Cohort characteristics are in Supplementary Table 2.

To assess the specificity of the lesion psychosis FC map to psychotic symptoms and not depressive symptoms, we used the Global ECT-MRI Research Collaboration (GEMRIC) dataset Version 3.4^31^ as a control cohort with depression. Of 1,043 participants in GEMRIC, 789 received ECT, and 254 were in control groups. Of the 789 who received ECT, 557 had T1-weighted images before and after ECT; 6 were excluded because the two images were identical, leaving 551. Of these, 528 participants had a depression rating at both time points (293 had HAM-D only, 121 MADRS only, and 114 both). Of the 528 participants, 370 were diagnosed with major depressive disorder, 83 with major depressive disorder with psychotic features, 53 with bipolar disorder, 5 with bipolar disorder with psychotic features, and no diagnosis was recorded for 17. All 27 contributing sites received ethics approval from their local ethics committee or institutional review board, and the centralized mega-analysis was approved by the Regional Ethics Committee South-East in Norway (No. 2018/769).

To test whether the lesion psychosis FC map is relevant to psychotic outcomes after TMS, we retrospectively analyzed a randomized, double-blind, sham-controlled trial of personalized TMS in participants at clinical high risk for psychosis at Shanghai Mental Health Center (Chinese Clinical Trial Registry ChiCTR-INR-16009566)^29^. Participants were recruited from the Shanghai At-Risk for Psychosis Program and met criteria for a prodromal syndrome on the Chinese version of the Structured Interview for Prodromal Syndromes/Scale of Prodromal Symptoms (SIPS/SOPS). Of 120 participants screened, 65 provided written informed consent and were randomized 1:1 to active or sham TMS with participants, raters, and analysts blinded to allocation; 58 (31 active, 27 sham) completed the TMS course and pre- and post-TMS assessments, and 55 (30 active, 25 sham) had one-year clinical follow-up and were included here. Clinical assessments were repeated one year after TMS, and conversion to psychosis was defined as a rating of 6 on at least one SIPS positive item at the one-year follow-up. The arms were comparable in age, education, and baseline symptom severity, but more participants in the active arm were female (60.0% vs 28.0%, p = 0.02). Age, sex, and education were included as covariates in the linear regression model used in the present study. The trial protocol was approved by the institutional review board of Shanghai Mental Health Center and all participants provided written informed consent. Cohort characteristics are in Supplementary Table 2. For more details on this study, see Tang et al., 2023^29^.

### TMS protocol

Each participant’s target was defined as the voxel within a 15-mm sphere in the left inferior parietal lobule (centered at MNI −47, −68, 36) with the strongest functional connectivity to the left hippocampus, and its MNI coordinate was recorded and used for neuronavigation. In the active TMS group, each TMS session delivered 1,500 pulses at 20 Hz and 110% of resting motor threshold as two blocks of 25 trains (30 pulses per 1.5-s train, 20-s inter-train interval) separated by one minute. Participants received five sessions per day, separated by 60-minute breaks, on two consecutive days (10 sessions, 15,000 pulses). The sham TMS group followed an identical protocol with the coil flipped 180°. For further details, see Tang et al., 2023^29^.

### ECT and MRI acquisition

Northwell participants received bitemporal ECT with a Thymatron device (900-mA brief-pulse stimulation, maximum charge 504 mC, 1-ms biphasic pulses, 30–70 Hz), given two to three times weekly with seizure threshold established at the first session. Methohexital and succinylcholine were used for anesthesia and muscle relaxation. T1-weighted images were acquired on a 3-Tesla Siemens Prisma scanner (MPRAGE, 0.8-mm isotropic voxels, repetition time 2400 ms, echo time 2.22 ms, inversion time 1000 ms, flip angle 8°) one week before the first ECT session and one week after the final session of the course.

NIMHANS participants received thrice-weekly bifrontal ECT at 1.5 times seizure threshold (NIVIQURE device, 800 mA, 1.5-ms pulse width; mean seizure threshold 116.9 ± 45.6 mC). Thiopentone and succinylcholine were used for anesthesia and muscle relaxation. T1-weighted images were acquired on a 3-Tesla Siemens Skyra scanner (MPRAGE, 1-mm isotropic voxels); the post-ECT scan was acquired 48–72 hours after the last ECT session.

GEMRIC participants received imaging and ECT according to local clinical practice at 27 sites (GEMRIC data release v 3.4. Treatment and imaging protocols of the consortium described in detail elsewhere^2,30^). Electrode placement was right unilateral in 269 participants (50.9%), bitemporal or bifrontotemporal only in 138 (26.2%), right unilateral and bitemporal in 65 (12.3%), other in 3 (0.6%), and not recorded in 53 (10.0%). Participants received a mean of 12.1 ECT sessions. Where recorded, the stimulus dose was titrated to seizure threshold in 275 of 432 participants, pulse width ranged from 0.25 to 1.0 ms, and anesthesia was induced with a barbiturate (n=219), etomidate (n=100), propofol (n=59), or ketamine (n=3). T1-weighted images were acquired at each site before the first and after the last ECT session according to the GEMRIC imaging protocol, with acquired voxel sizes from 0.5 to 1.3 mm.

TMS trial participants underwent MRI before TMS at Shanghai Mental Health Center on a 3-Tesla Siemens Verio scanner (T1-weighted images: 1-mm isotropic voxels; Resting-state fMRI: 3.5-mm isotropic voxels, repetition time 2500 ms, echo time 30 ms, eyes open). The resting-state data were used only to define each participant’s stimulation target. Our analyses used the recorded MNI coordinate of each target.

### Clinical outcomes

Northwell participants were rated with the Brief Psychiatric Rating Scale (BPRS) weekly through the ECT course (up to nine ratings per patient). Outcomes were analyzed as within-patient slope of scores across all available ratings to better account for variability in week-to-week changes. As a sensitivity analysis, we redid analyses replacing Northwell participants’ BPRS scores with a simpler post-minus-pre score (Supplement 1, “Scoring for Northwell participants”). The primary outcome was the BPRS total score across all available ratings. Following a meta-analysis of the BPRS-E factor structure^53^, positive subscores were defined as the total of items: hallucinations, unusual thought content, conceptual disorganization, suspiciousness, and grandiosity; negative subscores were defined as the total of BPRS items: blunted affect, emotional withdrawal, motor retardation. NIMHANS participants were rated with the Scale for the Assessment of Positive Symptoms (SAPS) and the Scale for the Assessment of Negative Symptoms (SANS) before and after the course, and the primary outcome was post-minus-pre change in SAPS + SANS. In a secondary analysis the two scales were analyzed separately for positive and negative scores. Because the cohorts used different symptom assessments, outcomes were z-scored within each cohort before pooling. In GEMRIC, depression change was defined as post-minus-pre change in the HAM-D or the Montgomery–Åsberg Depression Rating Scale (MADRS), z-scored within scale. Participants with both MADRS and HAM-D scores were assigned the mean of the two z-scores.

### Grey matter processing

T1-weighted images were processed with the Computational Anatomy Toolbox (CAT12, version 12.9)^32^ longitudinal pipeline with the option for detecting plasticity selected, which produces grey matter volume maps for each time point. ΔGMV was computed for each patient by subtracting the pre-ECT from the post-ECT grey matter map using the built-in SPM tool ImCalc. ΔGMV maps were not smoothed. GEMRIC images were processed with the identical CAT12 longitudinal pipeline. We followed quality control metrics from previous work, excluding imaging with an image quality rating (IQR) >2.8 and with gross motion artifact on manual review^14,15^. This quality control resulted in the removal of 2 subjects from the Northwell cohort, 1 subject from the NIMHANS cohort, and 0 subjects from the GEMRIC cohort. For regional analyses, we additionally derived parcellated volume changes from the CAT12 and the FreeSurfer longitudinal modules (Schaefer^33^ + Tian^34^, Desikan–Killiany–Tourville^35^, and NextBrain^36^ parcellations) and vertex-wise changes from the FreeSurfer longitudinal module (Supplementary Table 4). In each of the parcellation, voxelwise, and vertexwise analyses, ΔGMV was correlated with z-scored change in total psychotic symptoms (Spearman controlling for site, Benjamini-Hochberg false discovery rate correction).

### Normative functional connectivity mapping

Each schizophrenia patient’s unthresholded ΔGMV map was used as a continuous weighted seed in a normative resting-state functional connectome of 1,000 healthy adults^37^. This connectome was employed in the primary analysis as it is the same connectome that was used to generate the lesion psychosis FC map^28^. In GEMRIC, Lead-DBS (v3.2.1)^54,55^ was employed to estimate the FC of the ΔGMV maps using the Brain Genomics Superstruct Project (GSP)^56^ connectome. The normative connectome data were preprocessed as previously described^37,57^. The Lead-DBS and the GSP connectome were employed for the GEMRIC analysis because they are publicly available. For an alternative analysis using Lead-DBS and the GSP connectome to estimate FC of ΔGMV in the schizophrenia cohort, see Supplementary Table 5. For each of the 1,000 connectome subjects, the seed-weighted mean time series was correlated with the time series of every brain voxel. We performed a one-sample t-test on the Fisher transformation of these correlations, yielding a brain-wide map of t-values for each participant. This method is the same normative-connectome seeding approach used in prior lesion network mapping work^12^.

### Cross-site validation of schizophrenia sites

To test whether the relationship between FC and change in psychosis generalizes across the two schizophrenia sites, we built a training map at one site, tested it at the other site, and then performed the same analysis flipping which site was used as the training site. As in all analyses, change in psychotic symptoms was z-scored within each site. First, we generated a training map from the Northwell site: across Northwell participants, we computed the Spearman correlation between the FC of the ΔGMV and change in total psychotic symptoms at each voxel. Next, we calculated a single score for each of the NIMHANS participants by multiplying each voxel of the participant’s FC map by the same voxel of the Northwell training map and summing the products across voxels. We then repeated these steps using NIMHANS as the training site to score the Northwell participants. We z-scored the scores within each held-out site and pooled them into a single set of 57 out-of-sample scores. We then computed the partial Spearman correlation between these 57 scores and change in psychotic symptoms, controlling for site. P values were one-tailed, as the direction of the association was specified in advance by the training map. These steps were repeated separately for positive and negative symptoms, each with its own pair of training maps. As an alternative measure, we computed the spatial Spearman correlation between each held-out participant’s FC map and the training map (Supplementary Figure 2, Supplementary Table 5).

### Group-level network analysis and permutation analysis

At each voxel, FC values and symptom change were rank-transformed across participants and correlated controlling for site. This produced a voxel-wise map of FC of ΔGMV correlated with psychosis change, which we refer to as the ‘ECT psychosis FC map’. The ECT psychosis FC map was correlated with a previously published lesion psychosis FC map^28^, which was derived from the FC of lesions causing psychosis using a similar normative FC mapping method. To determine statistical significance, we ran a permutation test by randomly shuffling the change in z-scored psychosis scores across the 57 ECT participants 10,000 times, recomputing the voxel-wise map for each permutation, and correlating each recomputed map with the lesion psychosis FC map. Two-sided p values were used. We performed further analyses adding baseline symptom severity and total GMV change as covariates, restricting the outcome to positive or negative symptoms, and rebuilding the ΔGMV maps from volume-gain-only or volume-loss-only maps of each participant. Spatially smooth maps can correlate by chance, so we also tested the correlation between the lesion and ECT psychosis FC maps against 100,000 surrogate maps that preserve the spatial autocorrelation of the ECT psychosis FC map (eigenstrapping^38^). The correlation between the ECT and lesion psychosis FC maps remained significant using this null distribution of surrogates (p<0.00001) (Supplement 1, “Eigenstrapping”)

### Specificity among network FC maps

The ECT psychosis FC map was spatially correlated with 45 network FC maps. These maps were made using focal brain perturbations causally associated with a specific symptom or syndrome (e.g. dystonia, central pain syndrome) as seeds in a functional connectome. 26 of these maps were computed from our database by contrasting the FC of brain perturbations causing a given symptom against all remaining brain perturbations (total n=1309). 11 network FC maps were from our internal database and are not yet publicly available and 8 maps are publicly available^21,25,28,58–62^. Maps were ranked by absolute spatial correlation. One map was made from TMS sites as seeds in the functional connectome ^21^, and four from combining lesions and stimulation sites^25,63,64^. The rest were made using lesions as seeds in the functional connectome.

### Individual network alignment

To test if spatial similarity to the lesion psychosis FC map correlates with change in psychosis, we first correlated each participant’s FC map with the lesion psychosis FC map. Within each cohort independently, the spatial correlation values and clinical symptom changes were rank-transformed and related using a linear model. The resulting cohort-specific correlation coefficients were then Fisher *z*-transformed, weighted by n−3, and pooled to yield a combined correlation coefficient and two-sided *p*-value. As an alternative measure of ΔGMV within the lesion psychosis FC map, we computed the Spearman correlation of each patient’s raw ΔGMV map against the lesion psychosis FC map and correlated these values with each participant’s change in psychosis. For both metrics, we applied identical procedures across all 45 lesion network maps and ranked them by their *r* values.

### GEMRIC analyses

As described above, we computed GEMRIC ΔGMV maps using the CAT12 longitudinal pipeline and estimated functional connectivity using the ΔGMV whole-brain maps as weighted seeds in a normative connectome (n=1000), generating a voxelwise FC of ΔGMV after ECT for each participant. We then computed a partial Spearman correlation between these FC maps and the participants’ pooled (MADRS and HAM-D) depression scores, controlling for site. This yielded a group-level map of FC associated with Δdepression, referred to here as the ‘ECT depression map’ (Supplement 1, “Correlation of network maps and FC of ΔGMV in GEMRIC’). For each of the 27 folds, we generated a training map from all participants except those at one held-out site: at each voxel, we computed the partial Spearman correlation between the FC of ΔGMV and change in depression, controlling for site. Next, we calculated a single score for each participant at the held-out site by multiplying each voxel of the participant’s FC map by the same voxel of the training map and summing the products across voxels. As an alternative measure, we computed the spatial Spearman correlation between each held-out participant’s FC map and the training map. Within each held-out site, we then computed the Spearman correlation between these scores and the observed change in depression. The site-specific correlation coefficients were Fisher z-transformed, weighted by n−3, and pooled to yield a combined correlation coefficient. All 27 sites had at least four participants. Statistical significance was determined by permuting depression outcomes 10,000 times, regenerating the training maps and held-out scores, and recalculating the combined correlation for each permutation. P values were one-tailed, as the expected direction of the correlation was prespecified by the training maps (Supplementary Figure 2). As a sensitivity analysis, we redid these analyses adding the number of ECT sessions as a covariate (Supplement 1, “Number of ECT sessions in GEMRIC”).

As an exploratory analysis, we repeated the leave-one-site-out validation separately within three electrode placement groups labels: right unilateral only (n=269, 19 sites), bitemporal or bifrontotemporal only (n=138, 16 sites), and participants recorded as receiving both right unilateral and bitemporal ECT (n=65, 12 sites). Within each group, the training map for each held-out site was generated as above but only from participants of that group at the other sites, and held-out participants were scored with the dot product. Site-specific Spearman correlations were computed for held-out sites with at least four participants of the group (18 right unilateral, 9 bitemporal or bifrontotemporal sites, and 6 sites where participants received both; n=267, 125 and 54, respectively) and pooled by Fisher z, weighted by n−3. Statistical significance was determined by permuting depression outcomes among participants of each group 10,000 times, regenerating the training maps and held-out scores for each permutation. P values were one-tailed as above.

### Analysis of independent TMS trial in clinical high risk for psychosis

To test if the lesion psychosis FC map correlates with psychotic outcomes in TMS, we retrospectively analyzed a randomized, sham-controlled trial of transcranial magnetic stimulation in participants at clinical high risk for psychosis^29^. In that trial, 65 participants were randomized to active or sham TMS delivered to a personalized left inferior parietal target, defined per participant as the parietal voxel most functionally connected to the left hippocampus. 55 participants (30 active, 25 sham) completed one-year clinical follow-up, and conversion to psychosis was defined by a rating of 6 on any positive item of the Scale of Prodromal Symptoms. For each participant, we modeled the TMS-induced electric field at the stimulation site following previously described methods (a 12mm radius sphere, centered in the stimulation site, with weights decreasing from the center)^63,65,66^. We computed the Pearson correlation of each electric field and Spearman correlated each connectivity map with the lesion psychosis FC map, resulting in a single value for each participant of how strongly the stimulation site was correlated to the lesion psychosis FC map. We then performed an analysis of the active arm only with a two-sample t-test comparing stimulation-site connectivity between participants who did and did not convert (Figure 4).

We then modeled conversion as a function of this connectivity, treatment arm, and their interaction, controlling for age, sex, and education, using a linear model. Active TMS sites with greater connectivity to the lesion psychosis FC map were associated with lower risk of conversion to psychosis (Group x Connectivity interaction, F(1,48)=13.8, p<0.001). While this test has the benefit of comparing active and sham, thus accounting for the higher rate of conversion in the sham group, we do not report this as the main analysis as this result may have been in part driven by incidental higher connectivity to the lesion psychosis FC map in the participants who converted to psychosis in the sham arm.

## Data Availability

Analyses used MATLAB (R2024a and R2024b), Python 3, SPM12, CAT12 (12.9, r2577), FreeSurfer (8.1.0; 7.4.1 for GEMRIC), and Lead-DBS 3.2.1. Data and code for the schizophrenia participants are available from the corresponding author, with agreement from all contributors, on reasonable request. The data and code used for the GEMRIC analyses are available to all members of the GEMRIC consortium, with instructions on usage and data location on the internal GEMRIC server.

