## Supplement 1 for "Network-level brain changes after ECT correlated with clinical outcomes in schizophrenia"

### Supplementary Table 1. Previously reported correlations between symptoms and regional ΔGMV following ECT in schizophrenia.

| **Study** | **n** | **Measure** | **Reported Association** |
| --- | --- | --- | --- |
| Wang et al., 2019^1^ | 21 | Whole-brain VBM grey matter volume | Right parahippocampal / hippocampal volume increase correlated with PANSS positive subscore reduction |
| Jiang et al., 2019^2^ | 21 | FreeSurfer longitudinal module, Hippocampal segmentation^3^ (version 6.0, http://surfer.nmr.mgh.harvard.edu/) | Within the subgroup of responders, left CA4/hilar region (FreeSurfer label) hippocampal subfield increases associated with reduction in general psychopathology. |
| Shan et al., 2021^4^ | 70 | Whole-brain VBM grey matter volume | No significant correlations between ΔGMV and ΔPANSS |
| Kawashima et al., 2023^5^ | 11 | Whole-brain VBM grey matter volume | Left pregenual anterior cingulate cortex increase correlated with clinical improvement |
| Roy et al., 2025^6^ | 30 | Whole-brain Desikan-Killiany-Tourville parcellation | Bilateral amygdala increase associated with reduction in positive symptoms. Hippocampus changes not associated with outcomes. |

VBM=Voxel-based Morphometry; PANSS=Positive and Negative Syndrome Scale; ΔGMV=Change in grey matter volume

### Supplementary Table 2. Participant characteristics

|  | **Northwell Health, Zucker Hillside Hospital, New York** | **National Institute of Mental Health and Neurosciences (NIMHANS), Bengaluru** | **Global ECT-MRI Research Collaboration (GEMRIC)** | **Shanghai Mental Health Center, Shanghai**  **(TMS trial)** |
| --- | --- | --- | --- | --- |
| Patients analyzed | 28 | 29 | 528 | 55 (30 active, 25 sham) |
| Age, years | 37.5 ± 11.1 | 34.7 ± 10.5 | 51.3 ± 15.7 | Active 18.7 ± 5.8  Sham 19.6 ± 6.2 |
| Female | 32.1% | 44.8% | 58.1% | Active 60.0%  Sham 28.0% |
| Stimulation Site | Bitemporal | Bifrontal | RUL only = 269 Bitemporal only = 106 Bifrontotemporal = 32  RUL + bitemporal = 65 Other combination = 3 Not recorded = 53 | Left inferior parietal target personalized to peak hippocampal connectivity  Sham=coil flipped 180° |
| Symptom instrument | BPRS, repeated weekly through course | SAPS and SANS, pre and post | HAM-D (n=293) MADRS (n=121) Both (n = 114) | SIPS/SOPS and PANSS at baseline; SIPS at one-year follow-up |
| Outcome tested | Slope of total psychotic symptom change | (SAPS + SANS) post − pre | Depression change, z-scored within scale | Conversion to psychosis at one year (rating of 6 on ≥1 SIPS positive item) |
| Baseline severity | Total score 43.6 ± 10.6; positive subscore 13.1 ± 4.5; negative subscore 6.6 ± 4.0 | SAPS + SANS 19.0 ± 5.9 (SAPS 11.0 ± 2.9; SANS 8.0 ± 5.3) | HAM-D 23.6 ± 6.6 (n=293); MADRS 33.8 ± 8.6 (n=121) | SIPS total: active 34.2 ± 11.7; sham 32.9 ± 13.8  PANSS total: active 57.9 ± 13.7; sham 58.4 ± 13.1 |
| Symptom change | Total Psychotic Score, BPRS: −3.69 ± 12.70 | SAPS + SANS: −8.2 ± 5.3 (SAPS −6.7 ± 3.9; SANS −1.5 ± 3.2) | HAM-D −13.3 ± 9.7 (n=293); MADRS −20.0 ± 13.3 (n=121) | Converted to psychosis: Active 2/30 (6.7%) Sham 7/25 (28.0%) |
| Diagnoses | Schizophrenia | Schizophrenia | MDD = 370  MDD w/ psychotic features = 83  Bipolar = 53  Bipolar w/ psychotic features = 5  Not documented = 17 | Clinical high risk for psychosis |
| Excluded | 2 (image quality rating > 2.8 or gross motion) | 1 (image quality rating > 2.8 or gross motion) | 1 (image quality rating > 2.8) | 3 (missing one-year follow-up) |

RUL=Right unilateral; BPRS=Brief Psychiatric Rating Scale; SAPS=Scale for assessment of positive symptoms; SANS=Scale for assessment of negative symptoms; SIPS=Structured Interview for Prodromal Syndromes; SOPS=Scale of Prodromal Symptoms; PANSS=Positive and Negative Syndrome Scale; HAM-D=Hamilton Depression Rating Scale; MADRS=Montgomery–Åsberg Depression Rating Scale; MDD=Major Depressive Disorder

### Supplementary Table 3. Total grey matter volume change after ECT by site, measured by CAT12 and FreeSurfer

|  | **CAT12** | | | | **FreeSurfer** | | | |
| --- | --- | --- | --- | --- | --- | --- | --- | --- |
| Site | Pre-ECT, mL | Change, mL ± SD | Increased, n/N | p | Pre-ECT, mL | Change, mL ± SD | Increased, n/N | p |
| Northwell | 616.1 | +18.1 ± 19.2 | 25/28 | <0.001 | 642.8 | +16.0 ± 15.0 | 24/28 | <0.001 |
| NIMHANS | 563.4 | +6.8 ± 16.5 | 18/29 | 0.043 | 587.7 | +6.3 ± 14.4 | 21/29 | 0.024 |
| Combined | 589.3 | +12.3 ± 18.6 | 43/57 | <0.001 | 614.7 | +11.1 ± 15.3 | 45/57 | <0.001 |

Pre-ECT = mean total grey matter volume before ECT. Change = post-ECT minus pre-ECT, mean ± SD. Increased = participants with a net increase. p = Wilcoxon signed-rank test of change against zero. Change differed between Northwell and NIMHANS by 11.3 mL with CAT12 (Welch t-test p = 0.021) and by 9.7 mL with FreeSurfer (p = 0.016). The share of participants with an increase differed between sites with CAT12 (Fisher exact p = 0.029) but not FreeSurfer (p = 0.33). CAT12=Computational anatomy toolbox 12; ECT=Electroconvulsive therapy; NIMHANS=National Institute of Mental Health and Neurosciences; SD=Standard deviation; n=Individuals with increased total grey matter volume; N=Total individuals.

Supplementary Table 4. Regional, vertex-wise, and voxel-wise grey matter correlated with change in psychotic symptoms in schizophrenia cohort

| Analysis | Regions tested | Most Correlated Region | p_FDR_ |
| --- | --- | --- | --- |
| Schaefer-100 + Tian S4 parcellation (CAT12 longitudinal) | 162 | Right lateral PFC, r = −0.43 | 0.17 |
| Desikan–Killiany–Tourville parcellation (FreeSurfer longitudinal) | 62 | Left entorhinal, r = −0.25 | 0.68 |
| NextBrain parcellation | 789 | Left supramarginal cortex, r = −0.45 | 0.72 |
| Vertex-wise ΔGMV (FreeSurfer longitudinal, fsaverage, unsmoothed) | 299,881 vertices | Peak vertex: right superior frontal, r = +0.61 | 0.083 |
| Voxel-wise ΔGMV (CAT12 longitudinal) | 228,316 voxels | Peak voxel: MNI (54, −24, 38), r = −0.62 | 0.06 |

CAT12=Computational anatomy toolbox. FDR=Benjamini-Hochberg false discovery rate correction. PFC=Prefrontal Cortex.

### Supplementary Table 5. Connectome Comparison of Schizophrenia Cohort

| **Analysis** | **GSP connectome** | **Yeo connectome (used in main text)** |
| --- | --- | --- |
| ***Group-level ECT psychosis map correlated with lesion psychosis map  (Spearman correlation, controlling for site; p from 10,000 permutations of symptom change)*** | | |
| Total psychotic symptoms | r = 0.81, p = 0.012 | r = 0.81, p = 0.012 |
| Total, + baseline severity and total ΔGMV | r = 0.77, p = 0.025 | r = 0.78, p = 0.021 |
| Positive symptoms | r = 0.80, p = 0.012 | r = 0.79, p = 0.015 |
| Positive, + baseline severity and total ΔGMV | r = 0.68, p = 0.084 | r = 0.69, p = 0.070 |
| Negative symptoms | r = 0.67, p = 0.093 | r = 0.66, p = 0.100 |
| Negative, + baseline severity and total ΔGMV | r = 0.53, p = 0.242 | r = 0.51, p = 0.259 |
| ***Specificity among 45 lesion network maps  (Spearman correlation of the ECT psychosis map with each map)*** | | |
| Rank of the lesion psychosis map | 1 / 45 | 1 / 45 |
| Median \|r\| across all 45 maps | r = 0.33 | r = 0.31 |
| ***Cross-site validation  (Spearman training map built in one site, applied to the held-out site; pooled partial Spearman controlling for site, one-tailed)*** | | |
| Total psychotic symptoms, dot-product | r = 0.26, p = 0.027 | r = 0.26, p = 0.029 |
| Total psychotic symptoms, Spearman correlation | r = 0.23, p = 0.045 | r = 0.24, p = 0.035 |
| Positive symptoms, dot-product | r = 0.24, p = 0.035 | r = 0.24, p = 0.036 |
| Positive symptoms, Spearman correlation | r = 0.21, p = 0.061 | r = 0.22, p = 0.052 |
| Negative symptoms, dot-product | r = −0.02, p = 0.554 | r = −0.04, p = 0.619 |
| Negative symptoms, Spearman correlation | r = −0.01, p = 0.530 | r = 0.01, p = 0.483 |
| ***Individual network alignment, spatial correlation  (per-participant Spearman correlation of the FC of ΔGMV with the lesion psychosis map, related to outcome within each cohort and pooled by Fisher z; n=57)*** | | |
| Total psychotic symptoms | r = 0.30, p = 0.027 | r = 0.31, p = 0.021 |
| Positive symptoms | r = 0.30, p = 0.027 | r = 0.29, p = 0.032 |
| Negative symptoms | r = 0.21, p = 0.122 | r = 0.21, p = 0.137 |
| Rank of the lesion psychosis map, total symptoms | 1 / 45 | 1 / 45 |
| ***Individual network alignment, dot product  (per-participant voxel-wise dot product of the FC of ΔGMV with the lesion psychosis map; n=57)*** | | |
| Total psychotic symptoms | r = 0.29, p = 0.035 | r = 0.29, p = 0.035 |
| Positive symptoms | r = 0.29, p = 0.033 | r = 0.28, p = 0.036 |
| Negative symptoms | r = 0.20, p = 0.148 | r = 0.19, p = 0.178 |
| Rank of the lesion psychosis map, total symptoms | 1 / 45 | 1 / 45 |

FC=Functional Connectivity. ΔGMV= Change in Grey Matter Volume

The Yeo connectome was used to estimate FC of the schizophrenia cohort in the primary analysis, as this was the same connectome used to estimate the FC of lesions in the lesion psychosis FC map^7^. Lead-DBS and the Brain Genomics Superstruct Project (GSP) connectome were employed for the GEMRIC analysis because they are publicly available. ΔGMV, change in grey matter volume; FC, functional connectivity. To determine if results were dependent on the choice of connectome, we repeated all analyses in the schizophrenia cohort using the GSP connectome to estimate FC.

Supplementary Figure 1. Mean Grey Matter Changes After ECT in Schizophrenia Compared to Matched Participants with Depression

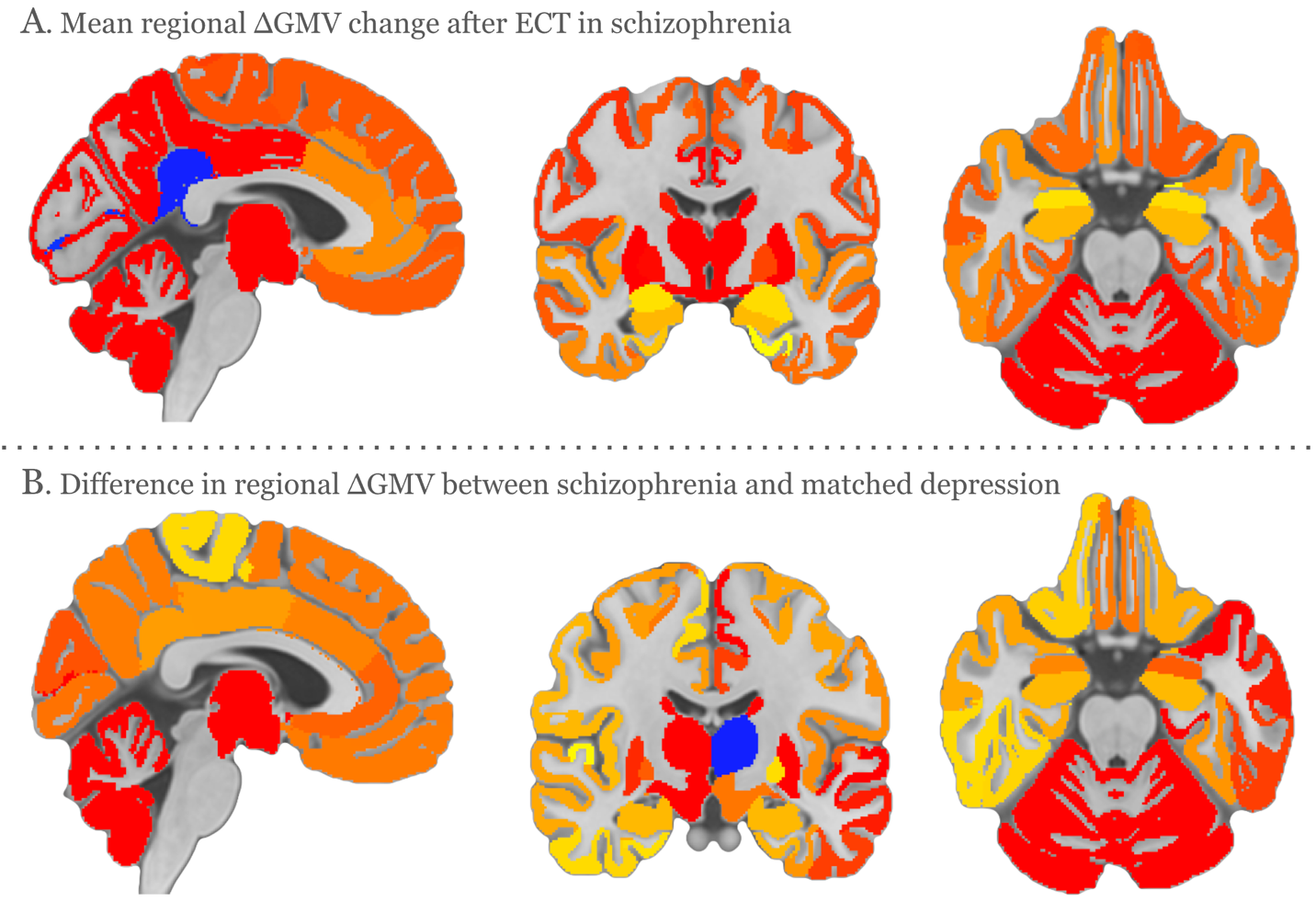

Panel A: Mean percent change in volume from before to after ECT in 80 FreeSurfer regions (62 Desikan–Killiany–Tourville cortical regions and 18 subcortical and cerebellar structures) across all participants with schizophrenia (n = 57; Northwell, n = 28; NIMHANS, n = 29). Panel B: Mean percent change at Northwell (n = 21) minus mean percent change in GEMRIC participants with depression (n = 21) matched one-to-one for sex, age (within 15 years), bitemporal electrode placement and number of ECT sessions (within 3), in percentage points. No region survived Benjamini-Hochberg false discovery rate correction (lowest q = 0.07).

Supplementary Figure 2. Cross-Site Validation

Cross-site validation. Total Psychotic Symptoms. Dot Product.

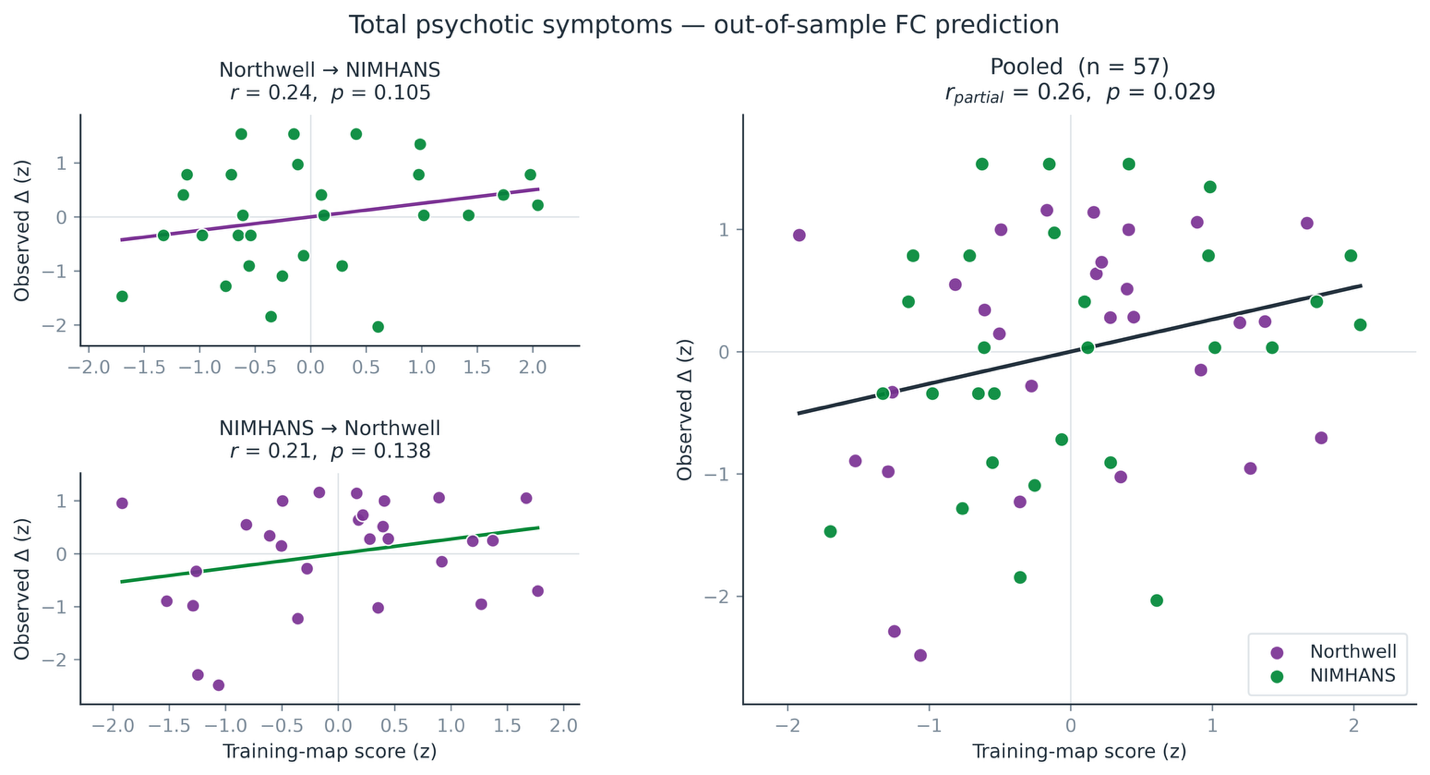

Cross-site validation. Positive Psychotic Symptoms. Dot Product.

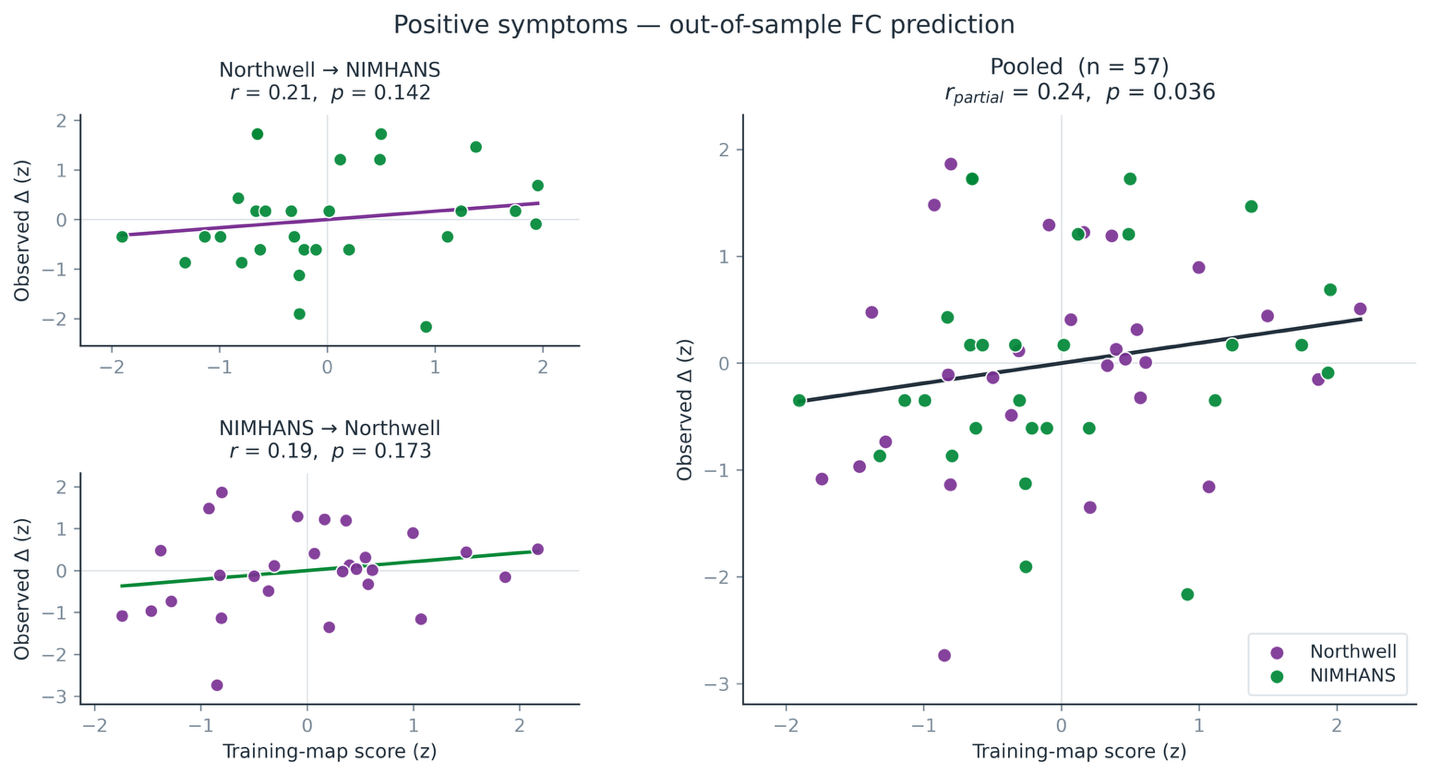

Cross-site validation. Negative Psychotic Symptoms. Dot Product.

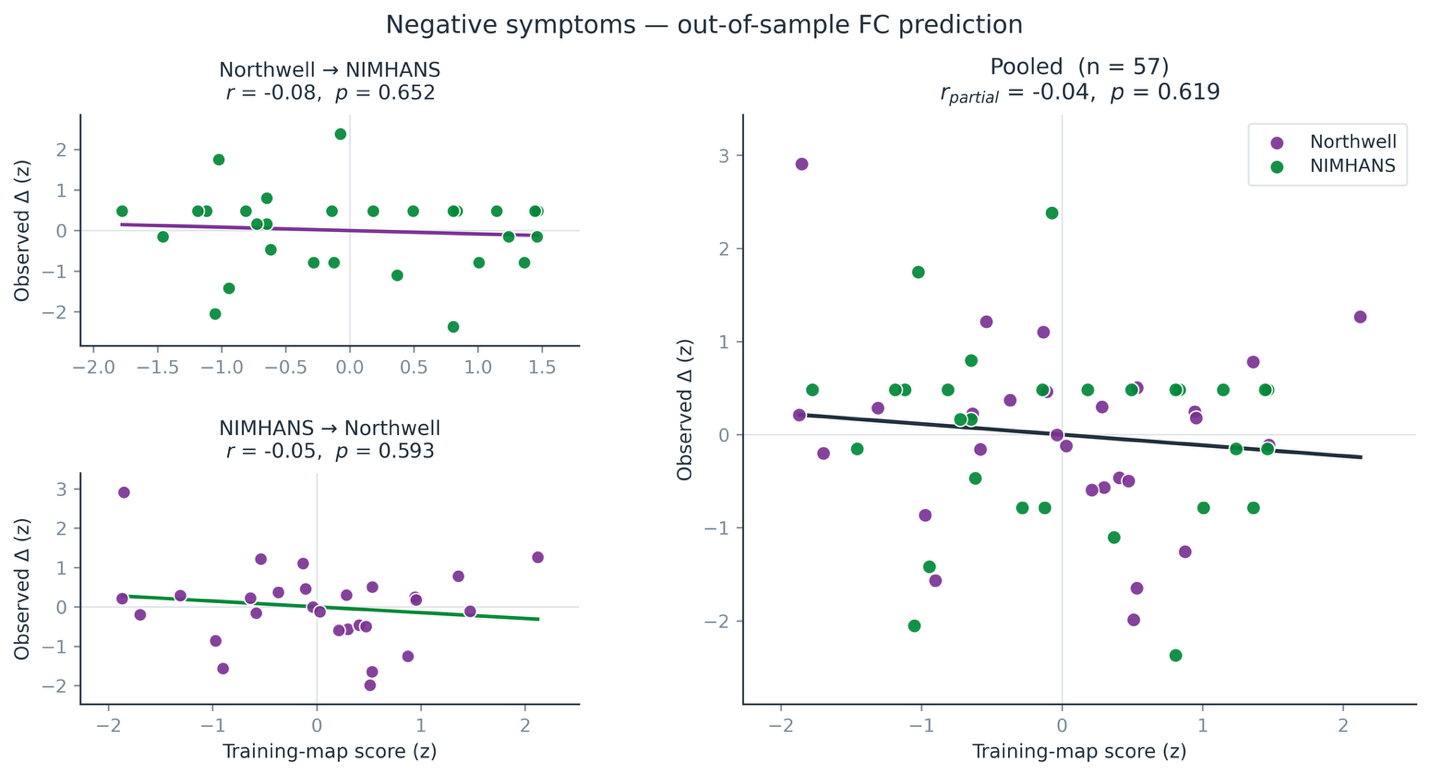

Cross-site validation. Total Psychotic Symptoms. Spearman Correlation.

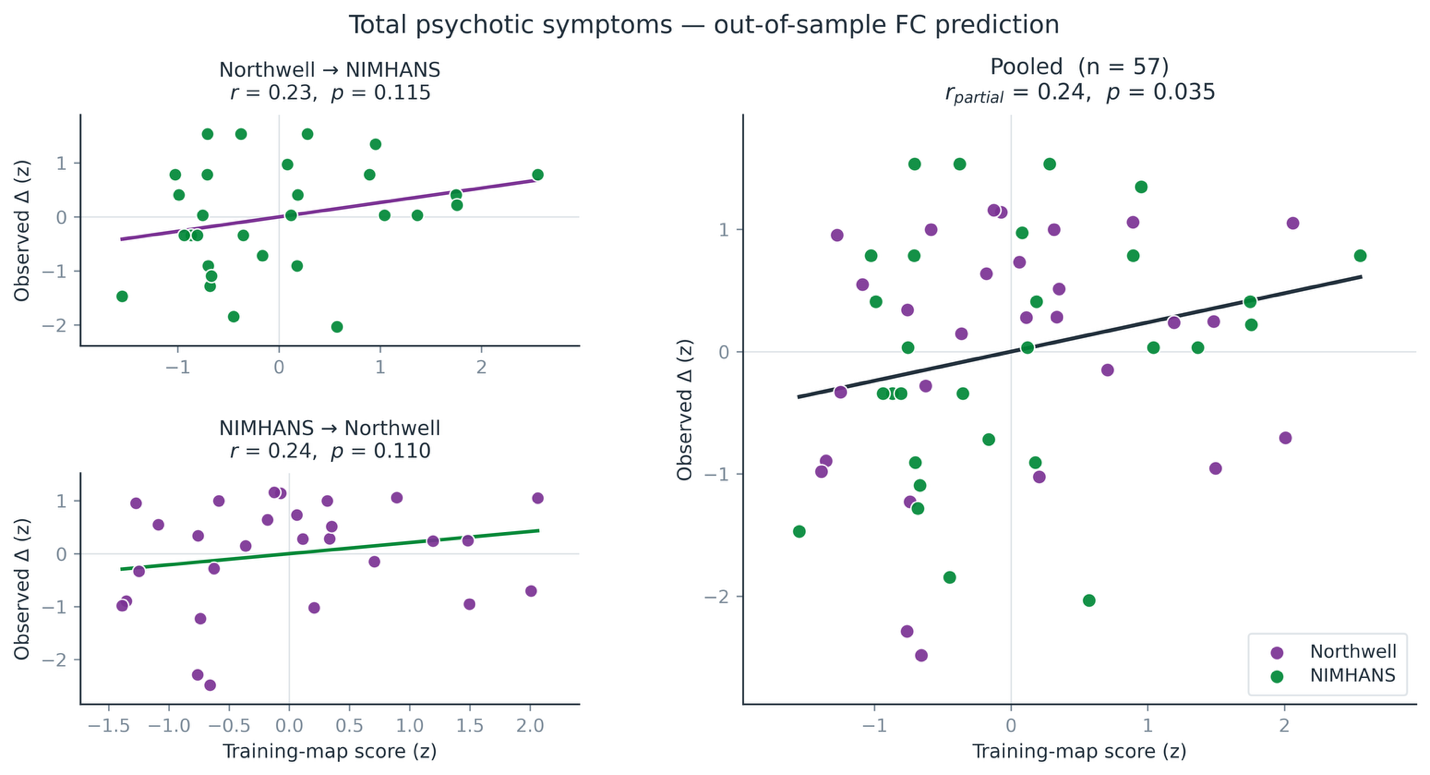

Cross-site validation. Positive Psychotic Symptoms. Spearman Correlation.

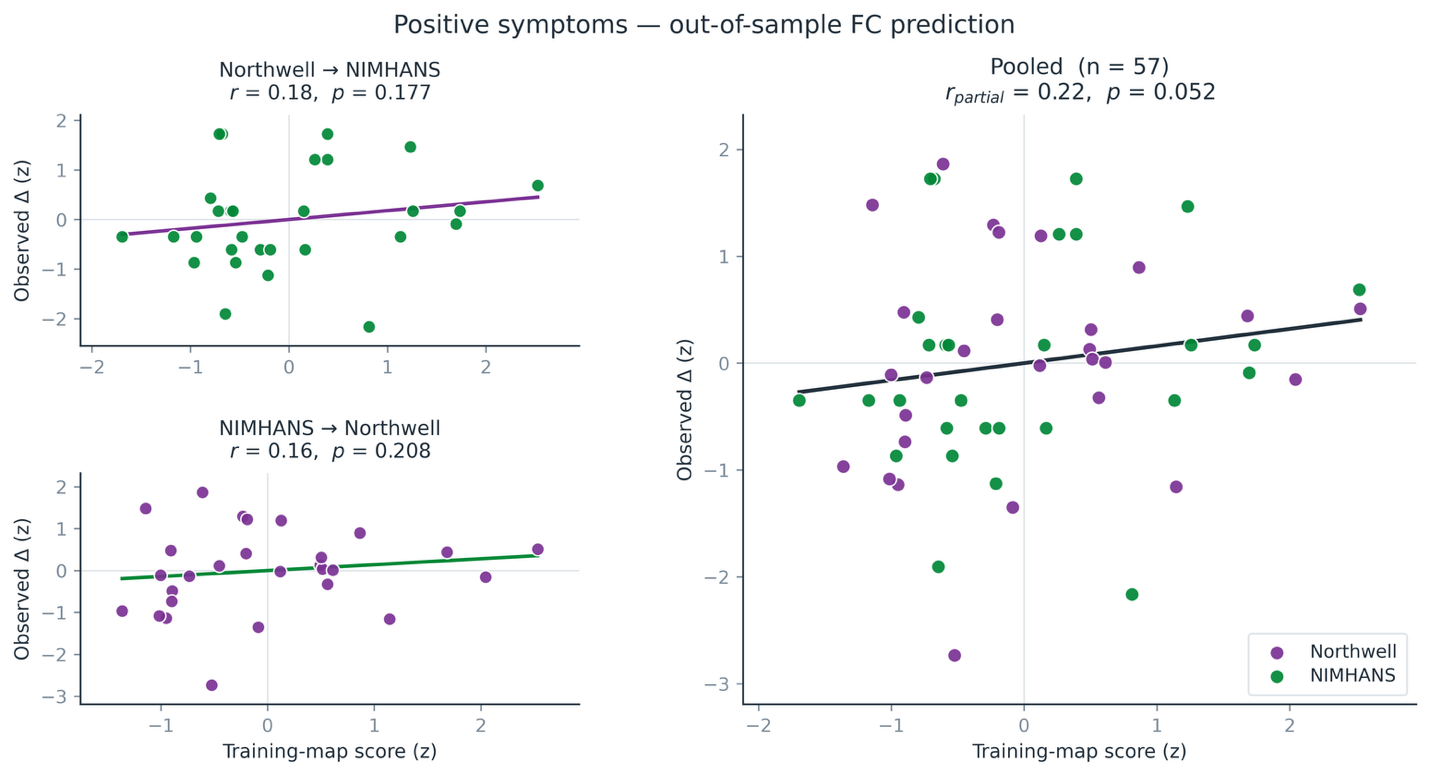

Cross-site validation. Negative Psychotic Symptoms. Spearman Correlation.

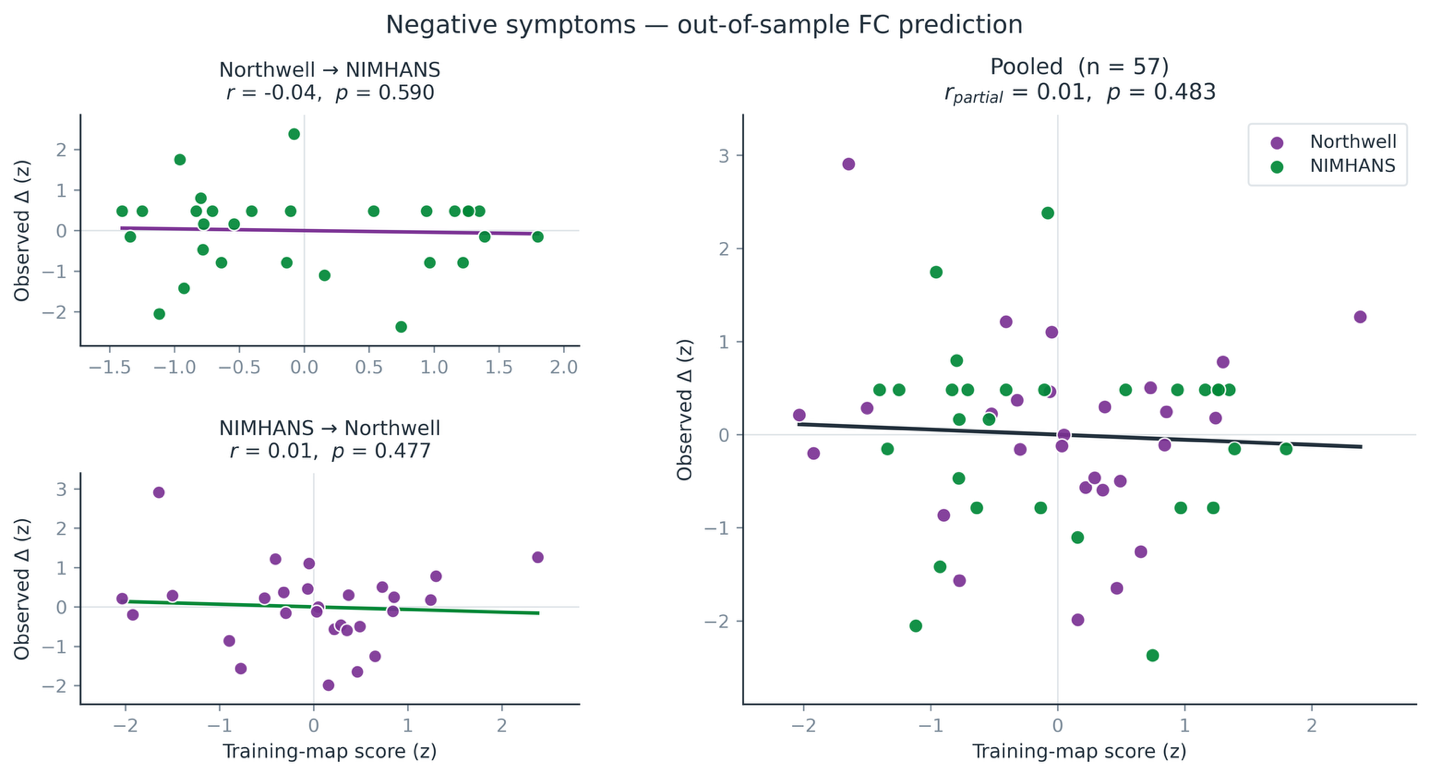

Functional connectivity (FC) maps of grey matter volume change after electroconvulsive therapy (ECT) were used to test associations with symptom change across Northwell (n = 28) and the National Institute of Mental Health and Neurosciences (NIMHANS; n = 29). For each symptom domain, a training map was generated by correlating FC at each brain location with symptom change in one cohort, then applied to participants in the other cohort using either a dot product or a spatial Spearman correlation. Within each plot set, the upper-left panel shows the Northwell training map applied to NIMHANS participants, the lower-left panel shows the reverse direction, and the right panel pools all 57 participants. Purple points represent Northwell participants, green points represent NIMHANS participants, and black lines show descriptive linear fits. All p values are one-sided tests, without adjustment for multiple comparisons.

Cross-site validation. Depressive Symptoms. Dot Product.

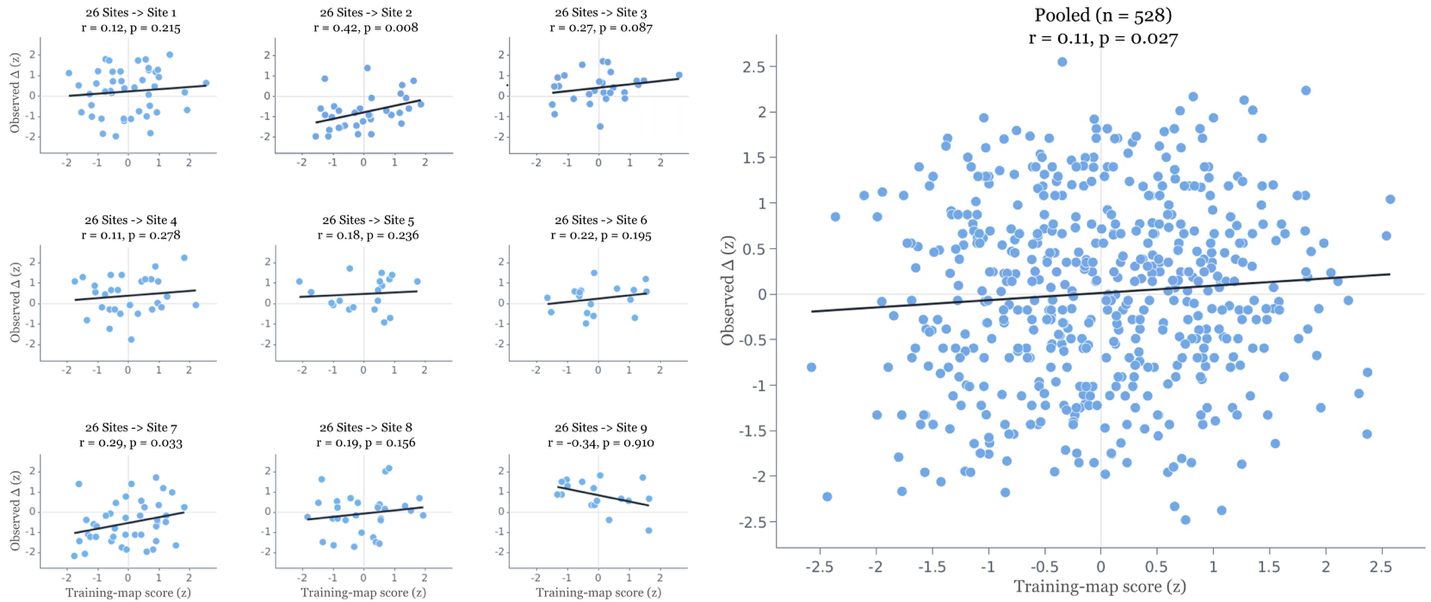

Cross-site validation. Depressive Symptoms. Spearman Correlation.

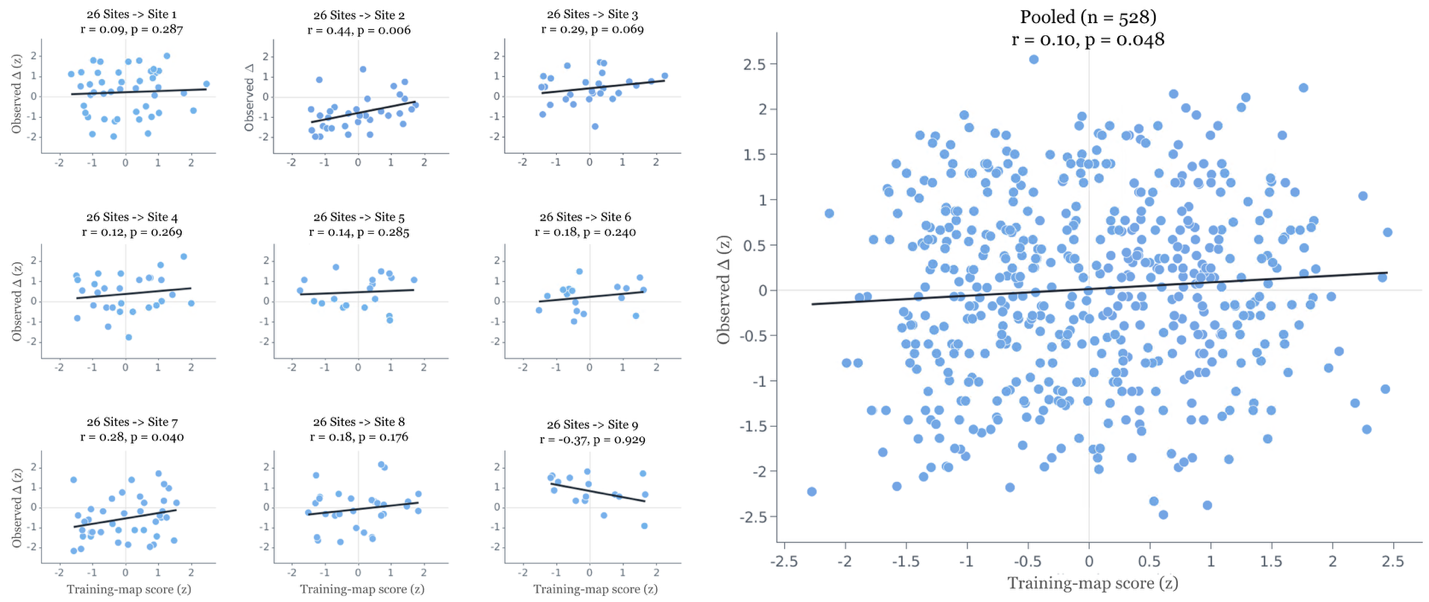

Cross-site validation. Bitemporal and Bifrontotemporal electrode placement. Depressive Symptoms. Dot Product.

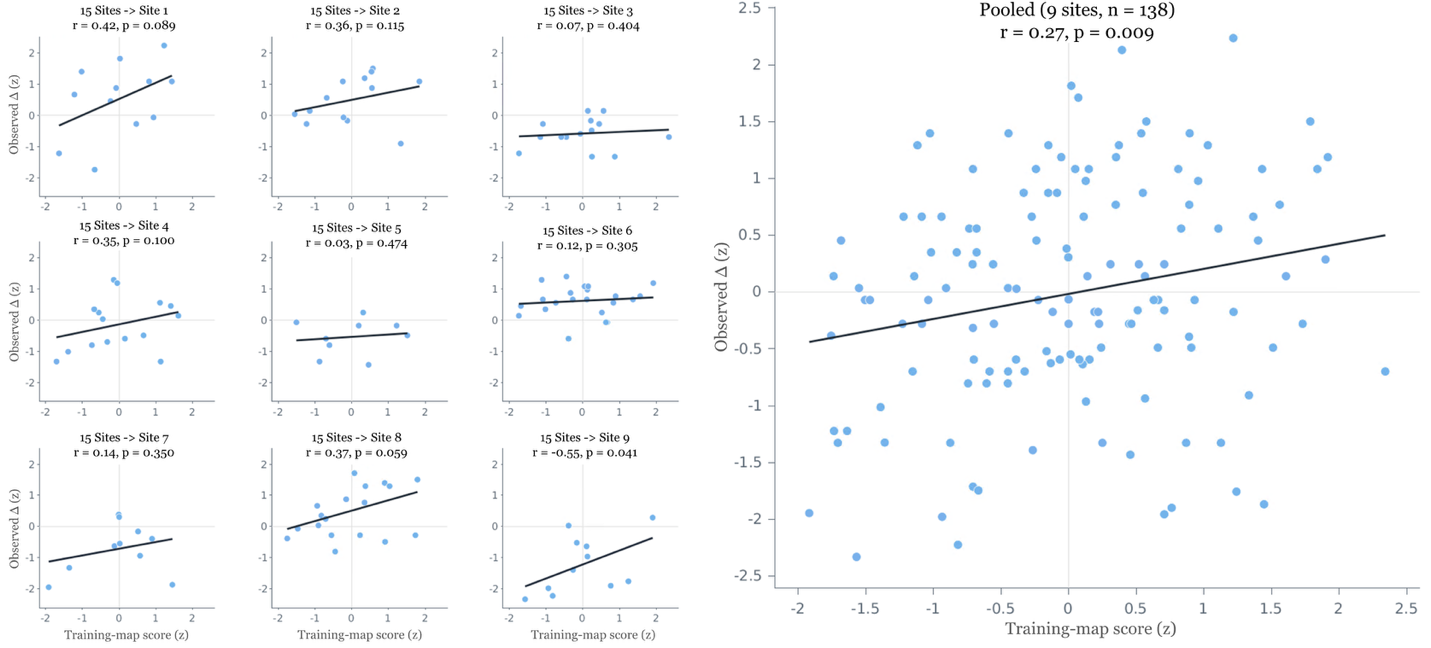

Cross-site validation. Bitemporal and Bifrontotemporal electrode placement. Depressive Symptoms. Spearman Correlation.

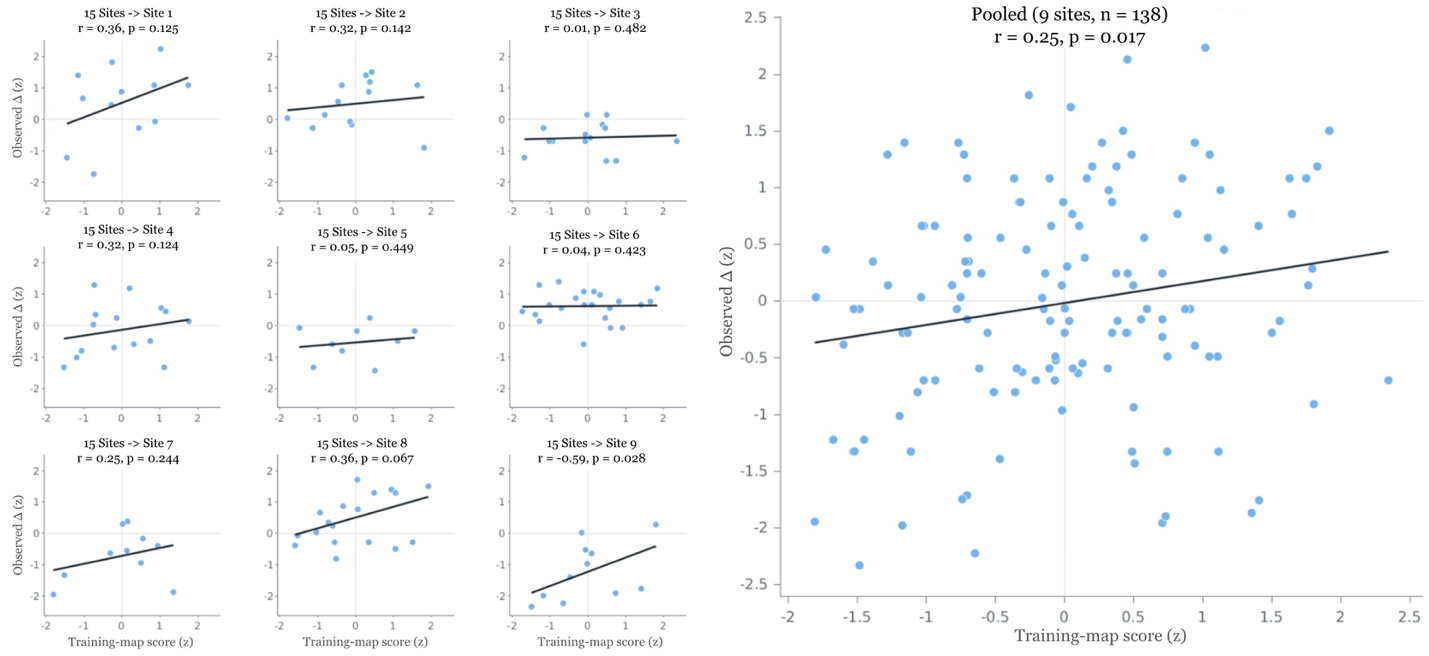

Cross-site validation. Right Unilateral Electrode Placement. Depressive Symptoms. Dot Product.

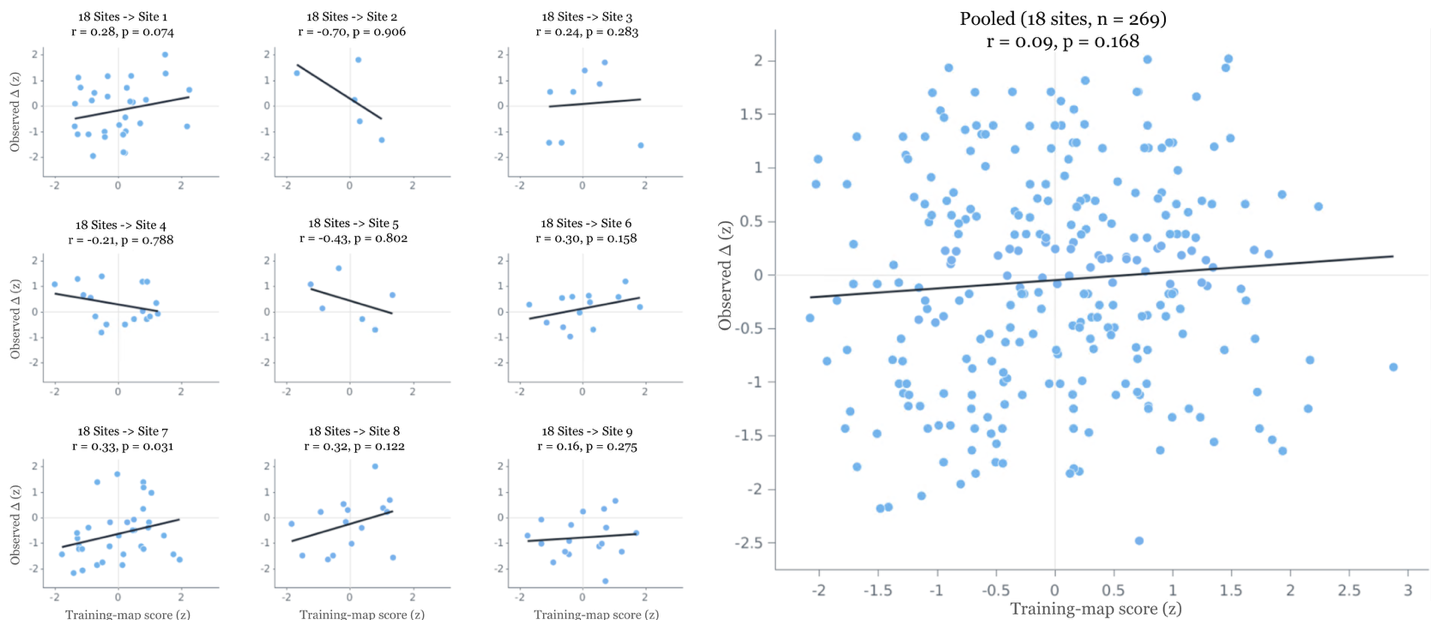

Cross-site validation. Right Unilateral Electrode Placement. Depressive Symptoms. Spearman Correlation.

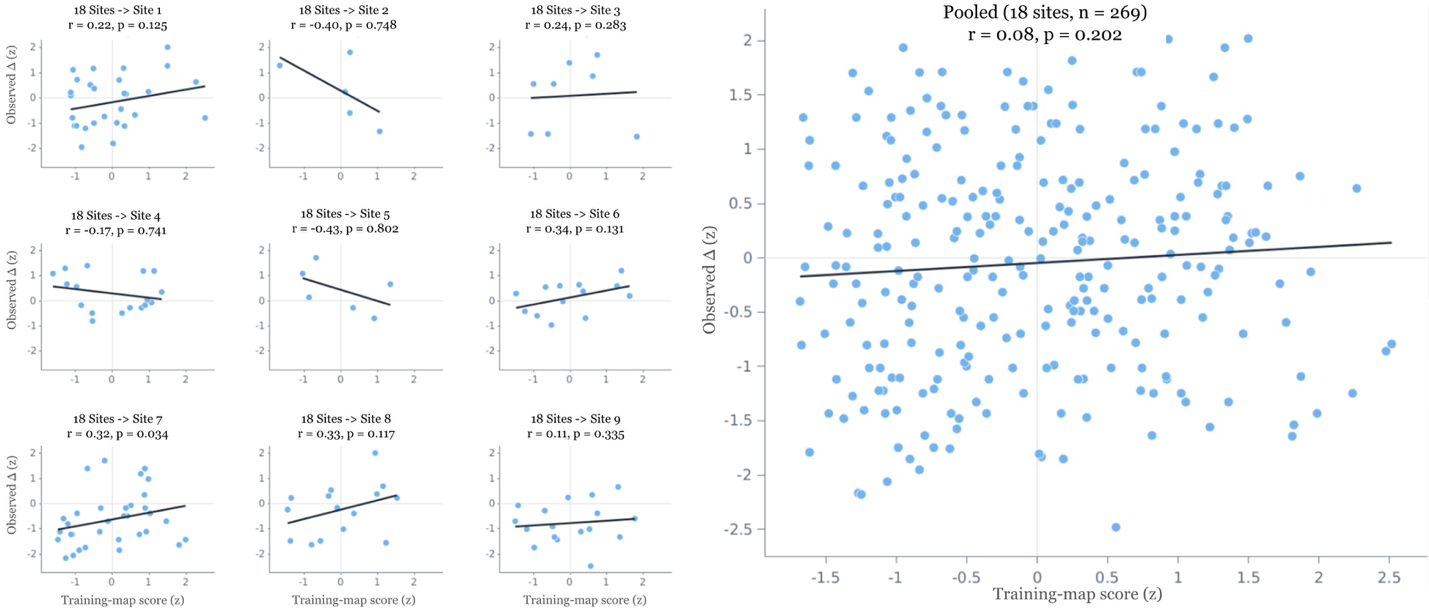

Cross-site validation. Right Unilateral Electrode + Bitemporal Placement. Depressive Symptoms. Dot Product.

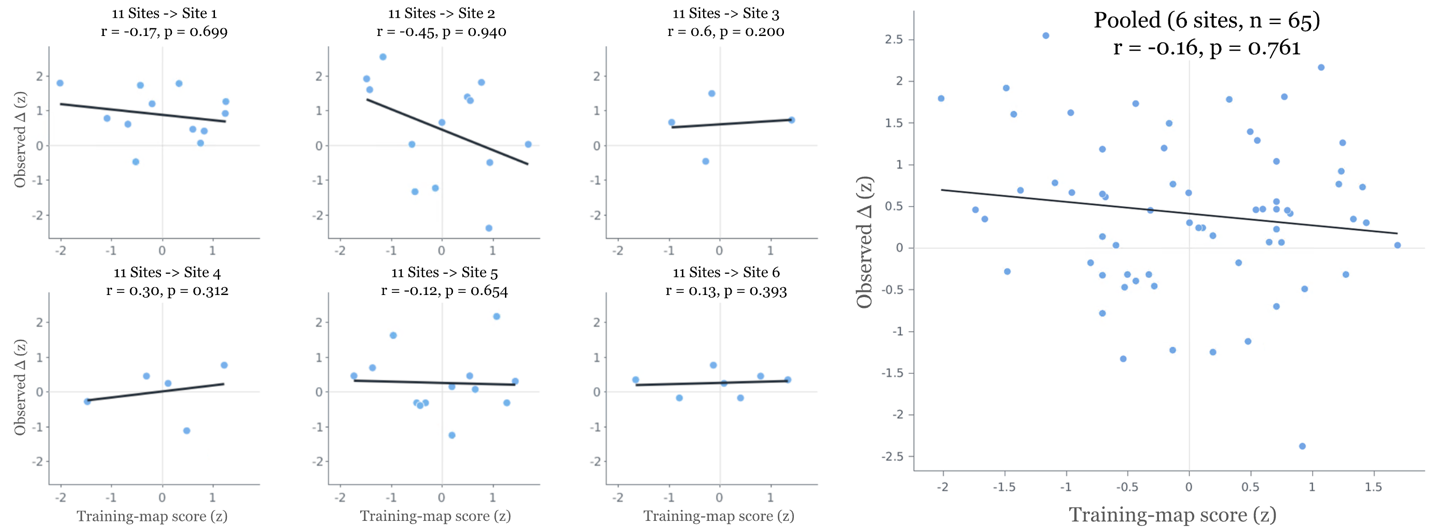

Cross-site validation. Right Unilateral Electrode + Bitemporal Placement. Depressive Symptoms. Spearman Correlation.

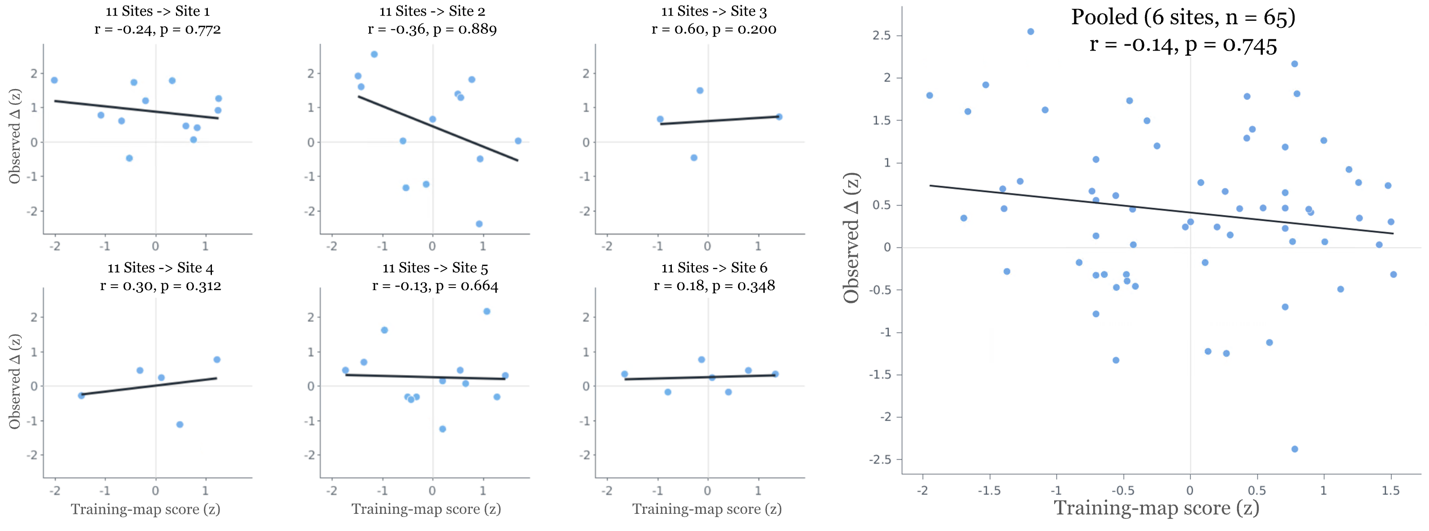

Functional connectivity (FC) maps of grey matter volume change after electroconvulsive therapy (ECT) were used to test associations with symptom change across 27 GEMRIC sites (n=528). For depression scores (z-scored HAM-D and MADRS), a training map was generated by correlating FC at each brain location with symptom change in 26 sites, then applied to participants in the held-out site using a dot product or, as an alternative measure, the spatial Spearman correlation between the participant’s FC map and the training map. Each small plot on the left shows examples of held-out GEMRIC sites. The large panel on the right shows all 528 held-out participants. The large panel gives the combined r across the 27 sites (Fisher z, weighted by n − 3), with one-tailed p from 10,000 permutations of depression scores.

The same analysis was repeated separately for the three electrode placement group labels: right unilateral only (n=269, 19 sites), bitemporal or bifrontotemporal only (n=138, 16 sites), and both right unilateral and bitemporal (n=65, 12 sites). The training map for each held-out site was generated from all other participants at all other sites of that electrode placement group. The title of each small plot on the left gives the number of training sites. Small plots show up to nine of the held-out sites with at least four participants of the group (right unilateral=18, bitemporal=9, and right unilateral + bitemporal=6 sites), each with its Spearman r and one-tailed p. The large panel on the right shows all held-out participants of the group with the combined r across the sites with at least four participants (Fisher z, weighted by n − 3), with one-tailed p from 10,000 permutations of depression scores within the group.

Scoring for Northwell participants

Schizophrenia participants from the Northwell site had weekly psychotic symptom severity ratings. To best represent the overall course of psychotic symptom severity, we used the slope of symptom change as opposed to a simpler post-minus-pre score, which would not account for the weekly ratings in between the start of treatment and the last rating. As a sensitivity analysis, we redid the primary analyses of this paper using a post-minus-pre score for the Northwell participants. Replacing the slope score with a post-minus-pre score for the Northwell participants did not substantially alter results: the ECT psychosis FC map correlated with the lesion psychosis FC map (r=0.773, p=0.018 using post-minus-pre score vs. r=0.81, p=0.012 using the slope score), the correlation between the lesion psychosis FC map and individual FC maps of ΔGMV tracks improvement in psychosis symptoms (r=0.30, p=0.029 using post-minus-pre score vs. r=0.31, p=0.021 using the slope score), the correlation between the lesion psychosis FC map and individual raw maps of ΔGMV tracks improvement in psychosis symptoms (r=0.29, p=0.032 using post-minus-pre score vs. r=0.30, p=0.025 using the slope score), and the cross-site validation was unchanged (r=0.26, one-tailed p=0.028 using post-minus-pre score vs. r=0.26, p=0.029 using the slope score).

Grey matter volume changes from ECT

We measured total grey matter volume change (post-ECT minus pre-ECT) with two pipelines. CAT12 reports total grey matter volume change in mL. The FreeSurfer longitudinal pipeline reports grey matter volume in mm³, which we divided by 1,000 to give mL.

Total grey matter volume increased at both sites with both methods (Supplementary Table 3; Supplementary Figure 1). The increase was smaller at NIMHANS than at Northwell with CAT12 (+6.8 vs +18.1 mL; Welch t-test p = 0.021) and with FreeSurfer (+6.3 vs +16.0 mL; p = 0.016). CAT12 and FreeSurfer change were highly correlated across participants (Pearson r = 0.92, p < 0.001; Northwell r = 0.92; NIMHANS r = 0.91).

Several factors could contribute to the difference in overall grey matter volume change between the two sites. The post-ECT scan was acquired 48–72 hours after the last session at NIMHANS and one week after at Northwell. Differentiating MRI abnormalities between 48–72 and 1 week has not, to our knowledge, been studied in ECT. As the overall course of brain changes after ECT is grey-matter volume increase lasting months^8^, we do not think the timing of the scans was the main contributor to the differences between sites. As Northwell participants received more ECT sessions than NIMHANS participants (mean 16.5 ± 4.4 vs 7.6 ± 1.0 sessions; Welch t-test p < 0.001), this difference is most likely to contribute to the difference in volume gain between the two cohorts. In GEMRIC, more sessions of ECT correlated with increased grey matter volume measured after the final session (FreeSurfer total grey matter volume change (percent) in 484 GEMRIC participants with a recorded number of sessions; Pearson r = 0.13, p = 0.005).

To compare the regional difference in ECT-induced grey matter volume in schizophrenia and in depression, we used the 62 cortical regions of the Desikan–Killiany–Tourville atlas and 18 subcortical and cerebellar grey matter structures (thalamus, caudate, putamen, pallidum, hippocampus, amygdala, nucleus accumbens, ventral diencephalon and cerebellar cortex) from the FreeSurfer longitudinal pipeline. For each region and participant, we computed the percent change in volume after ECT. For GEMRIC, we used the consortium’s FreeSurfer longitudinal results for participants who received ECT and had FreeSurfer results at both time points (n = 584), which, unlike the 528 in the main analyses, did not require CAT12 images or depression ratings at both time points.

Across all 57 participants with schizophrenia, mean regional volume increased by 2.2% (Northwell 3.0%; NIMHANS 1.4%). Volume increased on average in 77 of the 80 regions, 62 regions increased significantly (one-sample t-test, Benjamini-Hochberg false discovery rate q < 0.05), and no region decreased significantly (Supplementary Figure 1, Panel A). The largest increases were in the left entorhinal cortex (+6.4%), the amygdala (left +5.6%; right +5.7%), the right entorhinal cortex (+5.0%) and the hippocampus (left +4.7%; right +4.6%).

In an exploratory analysis, we investigated the difference in grey matter volume change after ECT between participants with schizophrenia and participants with depression. We matched participants from the Northwell cohort only, as no participants in GEMRIC were recorded as having received an equivalent electrode placement to the NIMHANS cohort (bifrontal). We compared the Northwell participants, all of whom received bitemporal ECT, with GEMRIC participants matched one-to-one for sex, age (within 15 years), electrode placement (bitemporal only) and number of ECT sessions (within 3). Matching yielded 21 pairs (Northwell vs GEMRIC: age 41.3 ± 10.1 vs 47.3 ± 9.0 years; 9 women in each group; 15.9 ± 3.7 vs 15.9 ± 3.9 sessions). The 21 GEMRIC participants came from six sites; 11 had depression without psychotic features, 9 depression with psychotic features and 1 bipolar depression. Regional change was compared between groups with Welch t-tests, with Benjamini-Hochberg false discovery rate correction across the 80 regions.

Northwell participants had larger increases than their matched GEMRIC participants (mean regional change +3.1% vs +1.2%; larger at Northwell in 79 of 80 regions). Total grey matter volume increased by 2.6% vs 0.9% (Welch t-test p = 0.021). No single region survived false discovery rate correction (lowest q = 0.07, for the right fusiform gyrus, pars orbitalis, insula and hippocampus; Supplementary Figure 1, Panel B). Results were similar when age was matched within 5 years (14 pairs; +3.8% vs +1.5%; total grey matter p = 0.045) or within 10 years (19 pairs; +3.2% vs +1.2%; p = 0.022).

These comparisons were not adjusted for site, scanner, or the interval between the last ECT session and the post-ECT scan, and the schizophrenia and GEMRIC data were processed with different FreeSurfer versions (8.1.0 and 7.4.1). The relatively restricted sample in which we could match age, sex, electrode placement, and number of ECT sessions limits any conclusions we can draw regarding differences in ECT-induced change in grey matter between participants with schizophrenia and those with depression.

Eigenstrapping

To test whether the correspondence between the ECT psychosis map and the lesion psychosis map could arise from the spatial autocorrelation of the maps alone, we complemented the outcome-permutation test, which keeps every map intact and breaks only the link between brain change and symptom change, with a spatial null model generated by eigenstrapping^9^, using the authors' Python package (eigenstrapping v0.1). The 2 mm MNI brain mask (228,453 voxels) was converted to a tetrahedral mesh (FreeSurfer mri_mc and Gmsh), and its first 1,000 geometric eigenmodes were computed (LaPy) and resampled to the voxel grid. These eigenmodes captured 89% of the variance of the ECT psychosis map and 95% of the variance of the lesion psychosis map. Surrogates were generated by randomly rotating the eigenmodes within each eigengroup and reconstructing each map with its original coefficients. We generated 100,000 surrogates of the ECT psychosis map and correlated each with the lesion psychosis map. The correlation between the ECT and lesion psychosis FC maps (Spearman r=0.81) was greater than chance when we generated surrogates of the ECT psychosis map (p<0.00001).

Principal Gradient and Connectome Degree Controls
We tested whether the pattern of the principal functional gradient^10^ or the weighted degree map of the normative connectome^11^ could account for the association between the lesion psychosis map and individual ECT outcomes.

First, we compared the lesion psychosis map with the principal gradient of macroscale cortical organization as correlates of individual outcomes. The principal gradient was obtained in MNI volume space from the CANlab Neuroimaging_Pattern_Masks repository, where it was projected from the cortical surface using registration fusion^12^. As the principal functional gradient is defined only in cortex, we restricted both maps to a common cortical mask of 174,077 voxels in which the gradient from the CANlab Neuroimaging_Pattern_Masks repository is non-zero. We then repeated the individual network alignment analysis within this mask. Alignment with the lesion psychosis map correlated with change in total psychotic symptoms (r = 0.33, p = 0.014) and ranked first among the 45 lesion network maps with cortical coverage. Alignment with the principal gradient did not correlate with outcomes (r = −0.15, p = 0.29) and ranked 23rd of 46 when ranked among the 45 lesion network maps. Controlling for each participant's alignment with the gradient, the lesion psychosis map still correlated with outcomes (r = 0.35, p = 0.012).

Second, we sought to determine the influence of the weighted degree map of the connectome on our results. We computed the sum of each voxel's Fisher-transformed correlations with all other voxels to obtain a weighted degree map. We then found the partial Spearman correlation between each individual's FC map and the lesion psychosis map, controlling for the degree map. After this adjustment, the alignment between each individual’s FC map and the lesion psychosis map maintained its correlation with change in total psychotic symptoms (r = 0.34, p = 0.010) and again ranked first among the lesion network maps. Alignment with the degree map itself did not correlate with outcomes (r = −0.16, p = 0.26), and adding each participant's degree alignment as a covariate did not remove the association with the lesion psychosis map (r = 0.30, p = 0.029). At the group level, the ECT psychosis map remained similar to the lesion psychosis map after the degree map was regressed out of both maps (r = 0.79, p = 0.005, 10k permutations).

Correlation of network maps and FC of ΔGMV in GEMRIC

As described in the manuscript, 26 of the network FC maps used as controls were computed from the 1309 FC maps in our database of focal brain perturbations causing 26 different symptoms. For each of these, the group of lesions causing a given symptom were compared in a voxelwise two-sample t-test to the remaining lesions. One of these maps was made from lesions causally related to depression. In an exploratory analysis, this lesion depression FC map was significantly correlated to the ECT depression FC map (r=0.70, p=0.025, 10k permutations, rank 1/45 network maps) and correlated with outcomes (r = 0.11, p = 0.017, rank 2/45). Raw ΔGMV correlation with the lesion depression map gave a similar correlation with outcomes (r=0.129, p=0.0035, rank 7/45). A convergent map built from multimodal brain perturbations (TMS/DBS/lesions)^13^ did not correlate with depression outcomes directly (r=−0.03, p=0.45; rank 34/45), but has been previously shown to correlate with outcomes when considering only the second principal component of volume change^14^.

Number of ECT sessions in GEMRIC

The number of ECT sessions was recorded for 442 of the 528 GEMRIC participants (24 of 27 sites; mean 12.1 ± 5.3 sessions, range 1–36). As a sensitivity analysis, we redid GEMRIC analyses in these 442 participants, including the number of ECT sessions as a covariate to the ECT depression FC map, to each leave-one-site-out training map, and to the correlation within each held-out site. Adding the number of sessions did not substantially weaken results. The ECT depression FC map correlated with the lesion depression FC map (r=0.679, p=0.040 with sessions vs. r=0.685, p=0.037 without; 10k permutations). The leave-one-site-out validation gave a weighted mean r=0.085 with sessions vs. r=0.043 when the same 442 GEMRIC participants were analyzed without the covariate (one-tailed p=0.11 vs. p=0.30; 10k permutations). The leave-one-site-out correlation reported in the main text (r=0.11, p=0.027) included all 528 participants. The session covariate strengthened rather than weakened the leave-one-site-out correlation in the subset of 442 participants with a recorded number of sessions, suggesting that the lower correlation reflects the participants with a recorded number of sessions rather than the covariate.
